# Real-world diagnostic yield and genetic spectrum of clinical exome sequencing in a large national kidney genetics clinic

**DOI:** 10.64898/2026.11.29.26369221

**Authors:** Bernt Popp, Georgios Eleftheriadis, Steve Seltzsam, Johannes Grünhagen, Sophie Saussenthaler, Angela Abad-Perez, Gerlineke Hawkins-van der Cingel, Friederike Bachmann, Felix Knauf, Evelyn Seelow, Michael M. Kaminski, Manuel A. Anderegg, Eva Schrezenmeier, Nina Rank, Jan-Paul Lerch, Dominik Müller, Julia Thumfart, Ute I. Scholl, Kai-Uwe Eckardt, Jan Halbritter

**Author notes:** These authors contributed equally to this work (Bernt Popp, Georgios Eleftheriadis). Corresponding author; Berlin Institute of Health at Charité, Hessische Straße 4A, 10115 Berlin, Germany,; Department of Medicine IV, Nephrology, Medical Center – University of Freiburg, Hugstetter Straße 55, 79106 Freiburg, Germany.

## Abstract

**Introduction:** Genetic testing is increasingly used in suspected monogenic kidney disease, yet data from routine European kidney genetics clinics remain scarce. We hypothesised that phenotype-driven exome sequencing achieves a high diagnostic yield and that clinical indication, rather than the exome workflow, determines who receives a diagnosis.

**Methods:** We analysed all patients of the Center for Rare Kidney Diseases (CeRKiD) at Charité – Universitätsmedizin Berlin who underwent exome sequencing between May 2021 and May 2025. Single-nucleotide and copy number variants (CNVs) were analysed in indication-specific virtual panels and later a broad gene panel. Predictors were assessed by multivariable logistic regression.

**Results:** Of 1,127 patients, 402 (36%) received a genetic diagnosis (95% CI 33–39%), 213/304 (70%) with and 189/823 (23%) without a cystic kidney disease indication. A CNV was a primary finding in 35/402 (8.7%) diagnosed patients. Yield was low for complement-mediated kidney disease (10%) and congenital anomalies of the kidney and urinary tract (8.6%). Of 421 patient–gene diagnoses, 289 (69%) involved five genes (*PKD1*, *PKD2*, *COL4A5*, *COL4A3*, *COL4A4*). Clinical indication, documented family history of kidney disease (yield 51% vs 26%) and, after adjustment, age (odds ratio 0.85 per decade, CI 0.77–0.95) predicted a genetic diagnosis, whereas the workflow change did not (odds ratio 0.97, CI 0.71–1.33).

**Conclusions:** As the first-tier genetic test at CeRKiD, exome sequencing establishes a diagnosis in more than one in three patients. Yield depends on the clinical indication and family history, supporting structured referral and CNV-aware testing in routine nephrology.

**Lay Summary:** Some kidney diseases are caused by a change in a single gene. A genetic test can find such changes, but how often it succeeds in everyday care is unclear. We studied test results of 1,127 patients seen at a centre for rare kidney diseases in Berlin, Germany, between May 2021 and May 2025. The test read the coding part of all genes, and the kidney disease suspected by the doctors decided which genes were examined first. A genetic cause was found in 36% of patients: most often in cystic kidney disease (77%) and least often in kidney malformations present from birth (8.6%). Patients with relatives affected by kidney disease and younger patients were diagnosed more often, but older age did not rule out a diagnosis. In 8.7% of diagnosed patients, the cause was a missing or extra piece of DNA, which the test must be set up to detect.

## Introduction

Chronic kidney disease (CKD) affects more than 10% of the global population and is projected to become the fifth leading cause of years of life lost worldwide by 2040^1^. In 10–36% of adults with CKD, the cause remains unknown^2^. Kidney biopsy, often essential for diagnosis, is invasive, not appropriate for all patients and often uninformative in advanced disease^3,4^. A recent KDIGO (Kidney Disease: Improving Global Outcomes) conference therefore listed potential indications for genetic testing in suspected monogenic kidney disease^5^.

Previous data show that monogenic disease accounts for an estimated 30–50% of childhood-onset and 10–20% of adult CKD^6^. In exome sequencing of mostly adult patients with CKD, the most common diagnoses were autosomal dominant polycystic kidney disease (ADPKD), caused by *PKD1* or *PKD2* variants, and type IV collagen (Alport spectrum) disease, caused by *COL4A3*, *COL4A4* or *COL4A5* variants^7^. Diagnostic yield ranges from about 10% in unselected adults^7^ to more than 40% in clinically selected cohorts^8^, and it depends on whether copy number variants (CNVs) are co-analysed^9^. Most large studies were conducted in research settings, so the yield of genetic testing in routine nephrology is less certain^8,10^. In Germany, earlier studies were small and examined transplant candidates^4,11^ or mostly young patients with a clinically presumed hereditary nephropathy enrolled in a research cohort^12^.

Even where genetic testing is available and reimbursed, implementation often lags behind. In a Dutch national survey, nephrologists named limited genetic literacy, difficulty selecting the right test and lack of consultation time as the main barriers^13^. Kidney genetics clinics address these barriers. Nephrologists select and refer patients, geneticists perform the testing, and both interpret the results together in the light of the phenotype. They have been evaluated in Australia, Ireland and the United Kingdom^8,14,15^.

Here we report the diagnostic outcomes of clinical exome sequencing as a first-tier genetic test at the Center for Rare Kidney Diseases (CeRKiD) at Charité – Universitätsmedizin Berlin during a four-year period. Beyond overall yield, we asked which clinical indications and patient characteristics predict a diagnosis, whether the transition of the genetic laboratory to a new capture kit and analysis pipeline changed yield, and how often a diagnosis fell outside the clinically suspected disease group.

## Methods

### Study design and participants

This retrospective single-centre cohort study included all patients seen in person at the CeRKiD kidney genetics clinic who received clinical exome sequencing between May 2021 and May 2025. Participants of the KTx Waitcomp study, which offers exome sequencing to kidney transplant candidates with CKD of unexplained cause (CKDx)^16^, are reported separately and were excluded from this analysis, as were patients whose exome was ordered by the study clinic but who were not enrolled. Patients who received the same broad CKDx panel elsewhere in the clinic were included. Children tested through paediatric nephrology, who are not seen at CeRKiD, were excluded. Repeat exomes of the same individual were merged, keeping the most definitive result (Figure 1 a; Supplementary Methods). The study was approved by the Ethics Committee of Charité – Universitätsmedizin Berlin as part of the CeRKiD study (EA4/066/21) and conducted in accordance with the Declaration of Helsinki. All patients, or their legal guardians, consented to genetic testing and the use of their data for scientific purposes.

**Figure 1:**
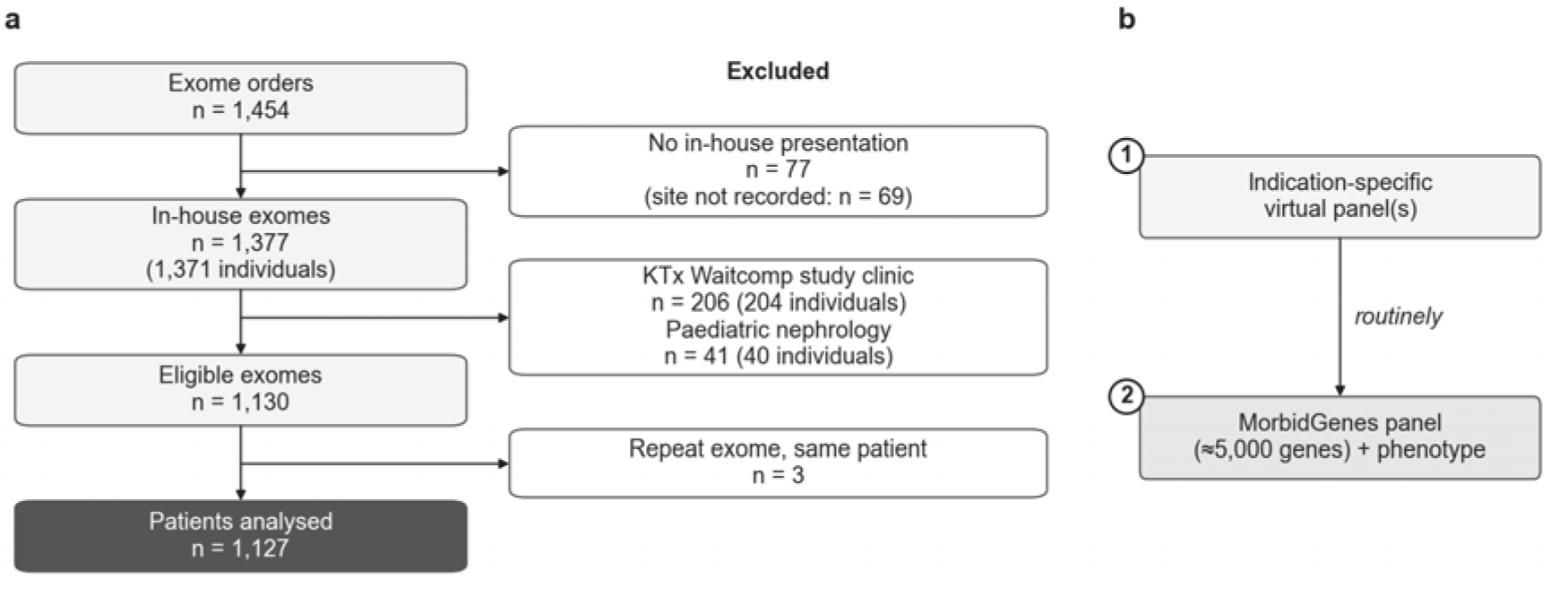
Cohort and analysis strategy. (a) Flow of exome orders to patients. (b) Stepwise analysis strategy used with the second capture kit; from November 2024, the *MUC1* VNTR was also genotyped with VNtyper 2. Alt text: Flow chart from all exome orders through the exclusions to the patients analysed, beside a diagram of the stepwise analysis from indication-specific gene panels to a broad gene panel.

### Clinical data

Clinical data documented before the first exome sample was received were extracted from TBase, the current electronic outpatient record and management system of CeRKiD^17^ (Table 1). They comprised kidney replacement therapy (KRT), kidney function, urinalysis and serum electrolytes, and, from the clinical notes, family history, age at onset of kidney disease, extrarenal manifestations and the clinical indication (Supplementary Methods). The 11 patients without a TBase record were excluded only from analyses of clinical data. For diagnosed patients, the clinical notes documented after the report of the first diagnostic exome were classified in the same way for consequences of the diagnosis. These were treatment started, stopped or not started, kidney biopsy not needed, new screening or referral, testing or counselling of relatives, assessment of a related living donor, and reproductive counselling. A consequence counted only when the notes linked it to the genetic result (Supplementary Methods).

**Table 1:** Characteristics of the 1,127 patients. Values are n (%) unless stated otherwise. ADTKD, autosomal dominant tubulointerstitial kidney disease; CAKUT, congenital anomalies of the kidney and urinary tract; CKD, chronic kidney disease; CKDx, CKD of unexplained cause; KDIGO, Kidney Disease: Improving Global Outcomes; KRT, kidney replacement therapy.

| Characteristic | Patients (N = 1,127) |
|---|---|
| Patients, n | 1,127 |
| Female, n (%) | 598 (53%) |
| Age at sample receipt, years |  |
| Mean (SD) | 44.4 (14.8) |
| Median [IQR] | 42.0 [33.2–56.7] |
| Paediatric (<18 years), n (%) | 3 (0.3%) |
| Capture kit, n (%) |  |
| SureSelect V6 or V8 | 621 (55%) |
| Twist Exome 2.0 | 506 (45%) |
| Indication groups per order, n (%) |  |
| One (single-indication order) | 981 (87%) |
| Two or more | 146 (13%) |
| Single-indication orders by group, n (%) |  |
| Glomerulopathy | 255 (26%) |
| Tubulopathy / nephrolithiasis | 272 (28%) |
| Cystic kidney disease | 262 (27%) |
| CKDx panel | 28 (2.9%) |
| Complement-mediated kidney disease | 77 (7.8%) |
| CAKUT | 35 (3.6%) |
| Nephronophthisis-related ciliopathy | 22 (2.2%) |
| ADTKD | 13 (1.3%) |
| Monogenic hypertension | 8 (0.8%) |
| Other | 9 (0.9%) |
| Before testing (data available, n = 1,109) |  |
| Kidney replacement therapy, n (%) | 189 (17%) |
| Dialysis | 66 (6.0%) |
| Kidney transplant | 123 (11%) |
| CKD G category, adults without KRT (n = 870), n (%) |  |
| G1 | 413 (47%) |
| G2 | 213 (24%) |
| G3a | 79 (9.1%) |
| G3b | 78 (9.0%) |
| G4 | 55 (6.3%) |
| G5 | 32 (3.7%) |
| CKD A category (n = 992), n (%) |  |
| A1 | 460 (46%) |
| A2 | 287 (29%) |
| A3 | 245 (25%) |
| Haematuria (n = 1,003), n (%) | 259 (26%) |
| Clinical indication at testing, n (%) |  |
| Glomerulopathy | 277 (25%) |
| Tubulopathy / nephrolithiasis | 289 (26%) |
| Cystic kidney disease | 289 (26%) |
| CKDx | 90 (8.0%) |
| Complement-mediated kidney disease | 68 (6.0%) |
| CAKUT | 39 (3.5%) |
| Nephronophthisis-related ciliopathy | 11 (1.0%) |
| ADTKD | 14 (1.2%) |
| Monogenic hypertension | 13 (1.2%) |
| Other | 14 (1.2%) |
| Not determined | 23 (2.0%) |

### Exome sequencing and variant interpretation

Exomes were captured with the SureSelect Human All Exon V6 or V8 kit (Agilent Technologies) for samples received until February 2024 and with the Twist Exome 2.0 kit (Twist Bioscience), including its mitochondrial spike-in, thereafter, and sequenced on Illumina platforms. Data from the first kit were processed with an in-house pipeline at Labor Berlin (first workflow), and data from the second with the varvis platform (Limbus Medical), with reports from April 2024 (second workflow, Supplementary Methods). CNVs were called from exome reads^18^, within the ordered panels in the first workflow and exome-wide in the second, which also covered mitochondrial DNA. From November 2024, the *MUC1* variable number tandem repeat (VNTR)^19^ was genotyped routinely from second-kit exomes with VNtyper 2^20^. Variants were always first analysed within the indication-specific virtual panels selected by the referring nephrologist (Figure 1 b). With the second kit, a second step followed routinely, also in solved cases: the MorbidGenes panel of about 5,000 diagnostically relevant genes^21^, with variants ranked by the similarity of each gene to the reported Human Phenotype Ontology terms (HPOSimScore)^22^. Exome-wide variant analysis was reserved for exceptional cases, such as consanguinity or a syndromic presentation. Variants were classified according to the American College of Medical Genetics and Genomics and Association for Molecular Pathology (ACMG/AMP) criteria^23^ and CNVs according to the ACMG and Clinical Genome Resource (ClinGen) technical standards^24^. From April 2024, a second senior scientist also reviewed every case independently (four-eyes principle). In the second workflow, phenotype-specific evidence (PP4) was applied to *PKD1* and *PKD2* variants following ClinGen guidance^25^. We estimated its effect by recomputing each class without it^26^. Secondary findings are not part of this analysis (Supplementary Methods).

### Definitions

Diagnostic yield was the proportion of patients with a pathogenic or likely pathogenic primary finding that explained the phenotype. Each gene carrying such a finding counted as one genetic diagnosis, so a patient could have more than one. Patients whose findings were limited to a variant of uncertain significance (VUS) or a risk allele (a variant reported as a risk factor or hypomorphic allele) were reported separately as possible diagnoses. Deletions or duplications of at least 50 base pairs were counted as CNVs. The ordered virtual panels defined the clinical indication, grouped into ten categories: glomerulopathy, tubulopathy or nephrolithiasis, cystic kidney disease, the broad CKDx panel, complement-mediated kidney disease, congenital anomalies of the kidney and urinary tract (CAKUT), nephronophthisis-related ciliopathy, autosomal dominant tubulointerstitial kidney disease (ADTKD), monogenic hypertension and other (Figure 2 a; Supplementary Methods). Analyses by indication included only patients whose ordered panels all belonged to the same indication group (single-indication orders). Diagnosed genes were assigned to disease groups with the Kidney-Genetics database (https://kidney-genetics.org)^27^ (Figure 3). A diagnosis was concordant if its disease group matched the clinical question, that is, the disease suspected in the notes before testing. Patients without such a note were excluded from this comparison (Supplementary Methods).

**Figure 2:**
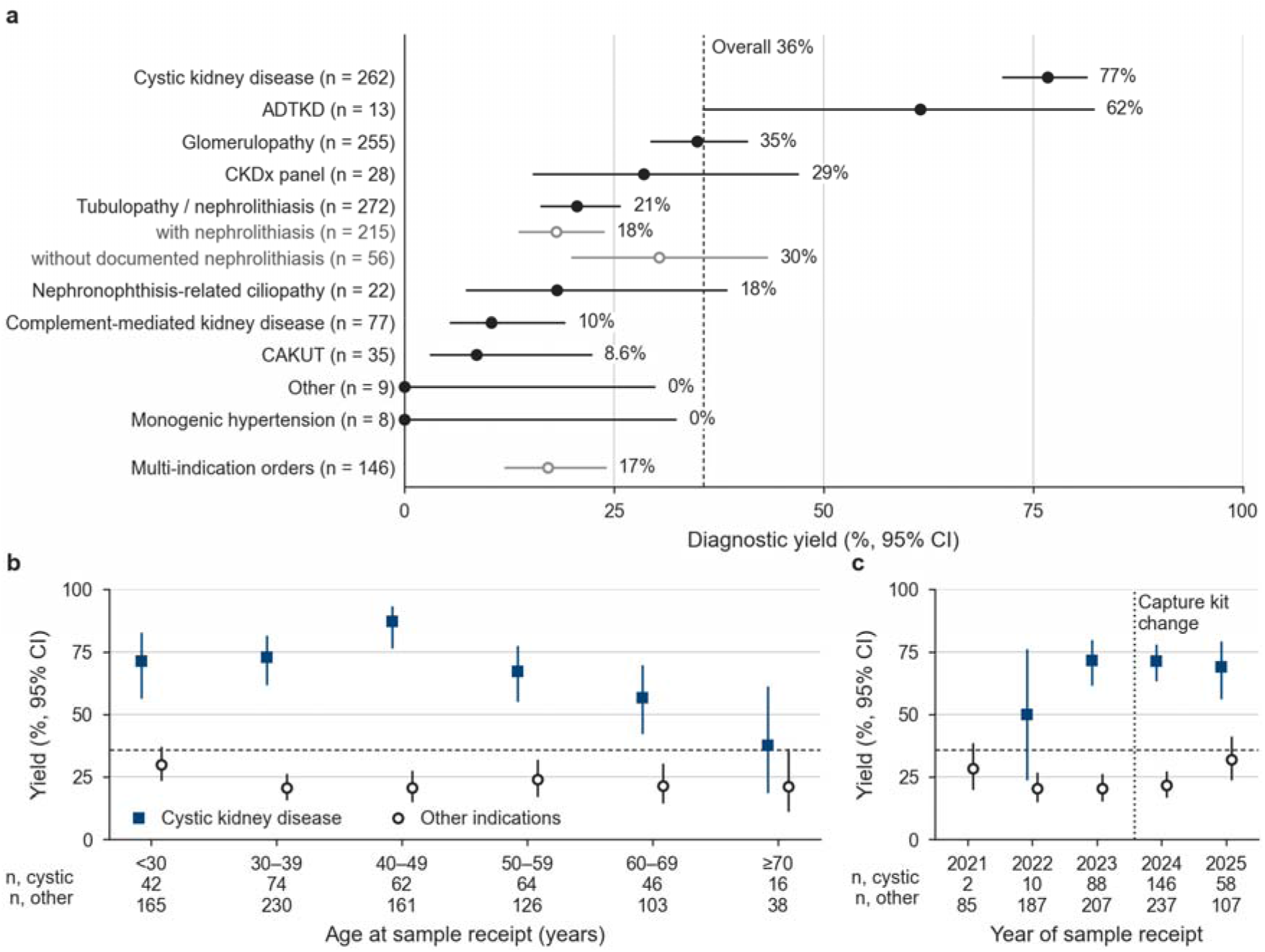
Diagnostic yield. (a) Yield by clinical indication for single-indication orders with 95% confidence intervals. Grey open circles under tubulopathy: these orders split by nephrolithiasis documented before testing (patients with a clinical record); at the bottom, orders spanning several indications. (b) Yield by age group for orders with cystic kidney disease (filled squares) and without (open circles). (c) Yield by year of sample receipt, split as in b; dotted line, change of capture kit and pipeline; years with fewer than 10 patients in a group are not shown. Dashed lines, overall yield of all 1,127 patients. ADTKD, autosomal dominant tubulointerstitial kidney disease; CAKUT, congenital anomalies of the kidney and urinary tract; CKDx, chronic kidney disease of unexplained cause. Alt text: Points with confidence intervals of diagnostic yield by clinical indication, highest for cystic kidney disease and low for complement-mediated kidney disease and congenital anomalies; points of yield by age group with and without cystic kidney disease; points of yield by year with and without cystic kidney disease, flat within both groups, and a line marking the capture kit change.

**Figure 3:**
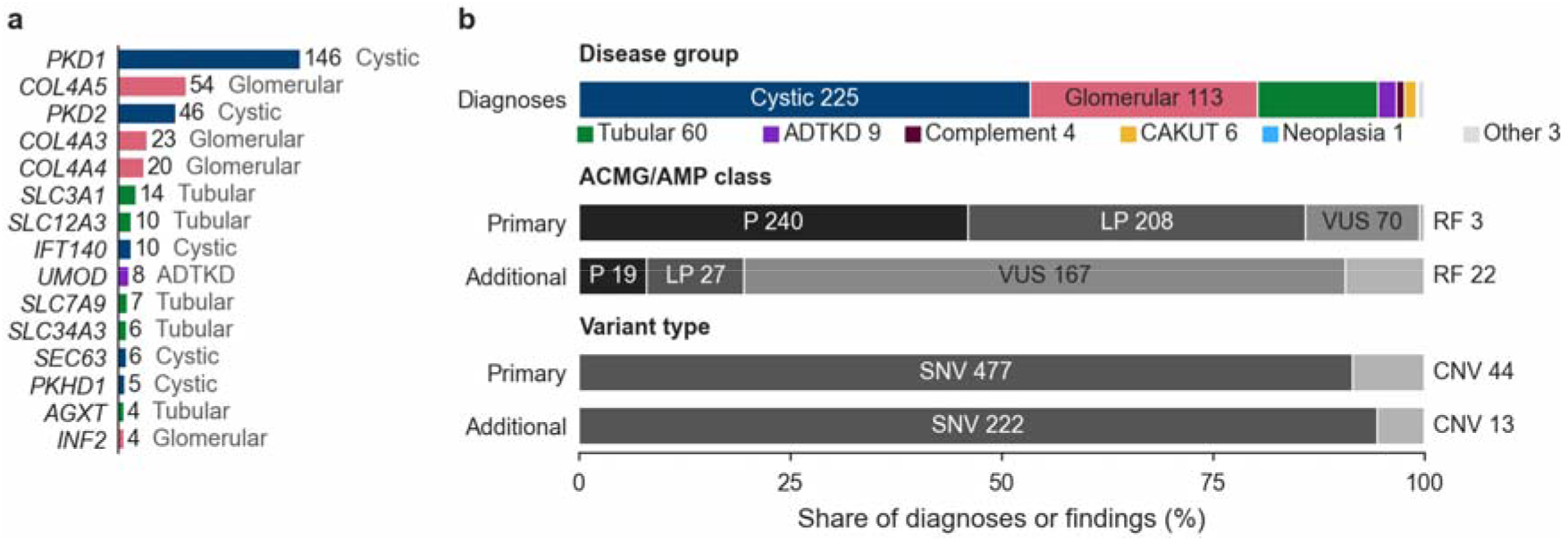
Genetic spectrum. (a) The most frequently diagnosed genes (number of diagnoses), coloured and labelled by disease group. (b) Disease group of all 421 genetic diagnoses, and ACMG/AMP (American College of Medical Genetics and Genomics/Association for Molecular Pathology) class and variant type of primary (521) and additional (235) findings, with counts. Cystic, cystic kidney disease/ciliopathy; Glomerular, glomerulopathy; Tubular, tubulopathy/nephrolithiasis; ADTKD, autosomal dominant tubulointerstitial kidney disease; Complement, complement-mediated kidney disease; Neoplasia, kidney neoplasia; Other, other/non-kidney; P, pathogenic; LP, likely pathogenic; VUS, variant of uncertain significance; RF, risk factor. Alt text: Bar chart of the most frequently diagnosed genes, led by *PKD1*, *COL4A5* and *PKD2*, beside stacked bars showing the disease groups of all diagnoses and the classification and variant type of primary and additional findings.

### Statistical analysis

Proportions are reported with Wilson score 95% confidence intervals (CIs) and were compared with Fisher’s exact test, or across indications with the χ² test. Predictors of a diagnosis among single-indication orders were assessed by multivariable logistic regression including indication, age per decade, sex and capture kit, which coincides with the change of analysis pipeline. A second model added the clinical characteristics documented before testing, and discrimination was measured as the optimism-corrected area under the receiver operating characteristic curve (AUC). Within indications, KRT was analysed with the Mantel–Haenszel method. Associations of laboratory phenotypes within indications were exploratory, and sensitivity analyses applied stricter definitions of a genetic diagnosis (Supplementary Methods).

## Results

### Study population

Of 1,454 exome orders, 1,377 were placed for patients seen in-house. We excluded 206 exomes (including repeat exomes) of 204 KTx Waitcomp study clinic patients and 41 exomes of 40 paediatric nephrology patients. After merging 3 further repeat exomes, 1,127 patients were analysed (Figure 1 a). All but 3 patients were adults (mean age 44.4 years, SD 14.8), and 598/1,127 (53%) were women (Supplementary Figure S1). Most orders (981 [87%]) targeted a single clinical indication, most often tubulopathy or nephrolithiasis, cystic kidney disease, and glomerulopathy (Table 1).

### Diagnostic yield

A genetic diagnosis was established in 402 (36%) patients (95% CI 33–39%): solved 400, most likely solved 2. Yield was 213/304 (70%) when a cystic kidney disease panel was ordered and 189/823 (23%) otherwise (CI 20–26%). A further 42 (3.7%) had a possible diagnosis resting only on a VUS or risk allele. Including them would raise the yield to 444 (39%). A CNV was a primary finding in 35/402 (8.7%) diagnosed patients and the only one in 24 patients. Median laboratory turnaround was 28 days (Supplementary Table S1).

### Yield by clinical indication

Among 981 single-indication orders, yield differed by indication (*P* < 0.001; Figure 2 a; Supplementary Table S2). It was highest for cystic kidney disease (201/262 [77%]) and ADTKD (8/13 [62%]), intermediate for glomerulopathy (89/255 [35%]), CKDx panel orders (8/28 [29%]) and tubulopathy or nephrolithiasis (56/272 [21%]), and low for nephronophthisis-related ciliopathy (4/22 [18%]), complement-mediated kidney disease (8/77 [10%]) and CAKUT (3/35 [8.6%]). Orders spanning several indications yielded 25/146 (17%).

### Yield by age, sex and capture kit

Crude yield did not differ significantly between women and men (224/598 [37%] vs 178/529 [34%], *P* = 0.19) or by age (odds ratio [OR] per decade 0.95, CI 0.88–1.04, *P* = 0.26). Older patients were more often tested for cystic kidney disease, which masked a decline in yield with age. Within cystic kidney disease, yield fell with age (OR 0.77, CI 0.65–0.91). Outside it, yield did not change significantly (OR 0.93, CI 0.83–1.04; interaction *P* = 0.069; Figure 2 b). Crude yield rose over the study period (OR per year 1.31, CI 1.17–1.46), mainly from 22% in 2022 to 36% in 2023, before the change of capture kit (Figure 2 c). At that time, in-house testing for polycystic kidney disease began, and the share of patients tested for cystic kidney disease rose from 5.1% to 30%. Adjusted for this indication, yield did not change over time (OR per year 1.06, CI 0.94–1.20). The crude yield was 193/621 (31%) with the first capture kit and pipeline and 209/506 (41%) with the second (*P* < 0.001). Among single-indication orders, yield did not differ between kits: 74/96 (77%) vs 127/166 (77%) in cystic kidney disease (*P* = 1.00) and 108/438 (25%) vs 68/281 (24%) in the other indications (*P* = 0.93).

### Genetic spectrum

The 421 genetic diagnoses (unique patient–gene pairs) involved 63 genes or CNV loci (Figure 3 a, b; Supplementary Table S3). Cystic kidney disease and ciliopathy genes accounted for 225/421 (53%) diagnoses, glomerulopathy genes for 113 (27%) and tubulopathy or nephrolithiasis genes for 60 (14%). The 5 most frequent genes explained 289 (69%) diagnoses: *PKD1* (n = 146), *COL4A5* (54), *PKD2* (46), *COL4A3* (23) and *COL4A4* (20; Supplementary Figure S2). Type IV collagen genes made up 97/113 (86%) of glomerular diagnoses, and the *PKD1*-to-*PKD2* ratio was 3.2. Among 164 adults with ADPKD not receiving KRT, those with *PKD2* variants had a higher estimated glomerular filtration rate than those with *PKD1* variants (age-adjusted difference 20.8 mL/min/1.73 m², CI 12.6–29.1). Among tubular disorders, cystinuria (*SLC3A1*, *SLC7A9*) and Gitelman syndrome (*SLC12A3*) were the most frequent diagnoses (Supplementary Table S3). Of 521 primary findings, 240/521 (46%) were pathogenic, 208 (40%) likely pathogenic, 70 (13%) VUS and 3 (0.6%) risk alleles, and 44 (8.4%) were CNVs (Figure 3 b; Supplementary Table S4). Of the 35 diagnosed patients with a CNV, 5 had larger chromosomal deletions or duplications (16p13.3 deletion including *PKD1* in 2, with the adjacent gene *TSC2* in 1; 16p11.2 deletion including *TBX6*, 17q12 duplication including *HNF1B* and 22q11.2 duplication including *CRKL* in 1 each). The others had gene-level deletions or duplications, most often of *PKD1* (n = 14). Diagnoses in 2 or more genes were made in 17/402 diagnosed patients (4.2%), 12 of them in different disease groups.

In the second workflow, PP4 was applied to 96/117 (82%) classified *PKD1* and *PKD2* single-nucleotide variants, at strong level in 64/96 (67%) of these (Supplementary Methods). Without it, 22/28 (79%) likely pathogenic variants would have been VUS and 31/65 (48%) pathogenic variants likely pathogenic, and the number of VUS would have risen from 17 to 39. Without PP4, 18/92 (20%) diagnosed patients with such a variant would have had no genetic diagnosis.

### Concordance with the clinical question

Of 353 diagnosed patients with a disease-specific clinical question before testing, 343/353 (97%) were diagnosed within the suspected disease group (Supplementary Figure S3). Among diagnosed patients with suspected cystic kidney disease, 24/203 (12%) had a diagnosis in neither *PKD1* nor *PKD2*, most often *IFT140* (8) or *SEC63* (6; Supplementary Table S5). Polycystic liver disease was documented in 6/6 patients with a *SEC63* diagnosis and kidney cysts in 2/6. Concordance was similar with the first kit (158/164 [96%]) and after the MorbidGenes panel was added routinely (185/189 [98%], *P* = 0.52). The documented clinical question agreed with the ordered panel in 788/879 (90%) patients (κ 0.87). Yield by the documented clinical question is shown in Supplementary Table S6.

### Predictors of a diagnosis

In multivariable analysis of 964 single-indication orders (Figure 4 a), cystic kidney disease was associated with a higher likelihood of a genetic diagnosis than glomerulopathy, the reference indication (OR 6.48, 95% CI 4.34–9.68). Tubulopathy (0.47, 0.31–0.69), complement-mediated kidney disease (0.20, 0.09–0.44) and CAKUT (0.17, 0.05–0.56) were associated with a lower likelihood. Adjusted for indication, each additional decade of age reduced the odds of a diagnosis (OR 0.85, CI 0.77–0.95), and without cystic kidney disease the estimate was 0.89 (CI 0.79–1.00; Supplementary Figure S4). After adjustment, neither sex (OR for men 1.00, CI 0.73–1.35) nor capture kit and pipeline (OR 0.97, CI 0.71–1.33) was associated with a diagnosis.

**Figure 4:**
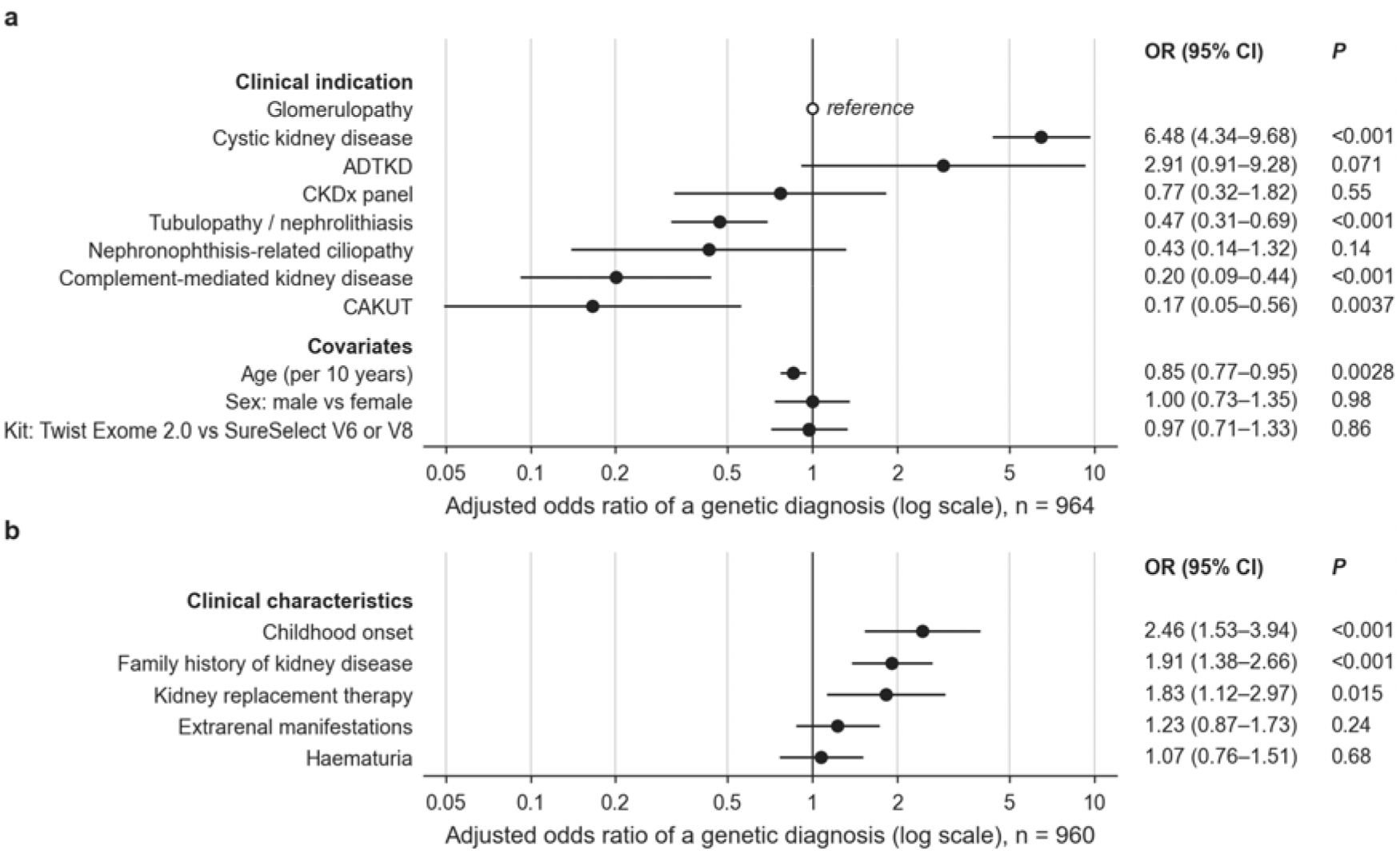
Predictors of a genetic diagnosis. Adjusted odds ratios with 95% confidence intervals from multivariable logistic regression of single-indication orders. (a) Clinical indication, age, sex and capture kit; glomerulopathy and the first capture kit are reference categories. (b) Clinical characteristics documented before testing (documented versus not documented), added to the same model in patients with clinical data. ADTKD, autosomal dominant tubulointerstitial kidney disease; CAKUT, congenital anomalies of the kidney and urinary tract; CKDx, chronic kidney disease of unexplained cause. Alt text: Two forest plots of odds ratios on a logarithmic axis. In the first, cystic kidney disease lies above one and tubulopathy, complement-mediated kidney disease and congenital anomalies below; in the second, family history, childhood onset and kidney replacement therapy lie above one.

The second model added the clinical characteristics documented before testing (960 patients; Figure 4 b; Supplementary Table S7). A family history of kidney disease (yield 217/425 [51%] vs 181/691 [26%] without a documented family history; odds ratio 1.91, CI 1.38–2.66), childhood onset and KRT at testing were independently associated with a diagnosis, but haematuria and extrarenal manifestations were not. The model discriminated well between diagnosed and undiagnosed patients (AUC 0.81, optimism-corrected 0.80). No simple selection criteria could replace testing all referred patients (Supplementary Table S8). Testing only patients with a documented family history would have covered 38% of patients and found 55% of diagnoses. Adding childhood onset, extrarenal manifestations, kidney cysts or haematuria found 90% of diagnoses but required testing 81% of patients.

KRT was common in low-yield indications and rare in cystic kidney disease. Crude yields were therefore similar with and without KRT (51/153 [33%] and 324/807 [40%], *P* = 0.12), whereas the OR stratified by indication was 1.57 (CI 1.00–2.45, Supplementary Table S9). Neither the CKD GFR stage (KDIGO G category) nor the albuminuria stage (A category)^28^ improved the model (likelihood-ratio *P* = 0.68 and *P* = 0.79). Within glomerulopathy, the yield was 33/66 (50%) with and 24/86 (28%) without haematuria (OR adjusted for age, sex and proteinuria 2.63, CI 1.32–5.24). Of the diagnosed patients with haematuria, 33/33 (100%) had a *COL4A3*–*COL4A5* diagnosis. Within the tubulopathy indication, 215/271 (79%) of patients with a clinical record had documented nephrolithiasis and a yield of 39/215 (18%), compared with 17/56 (30%) in the remainder without documented nephrolithiasis (*P* = 0.062; Figure 2 a). Hypokalaemia and hypomagnesaemia were associated with a higher yield (adjusted ORs 2.93 and 3.76) and pointed to Gitelman syndrome: *SLC12A3* accounted for 9/12 diagnoses in patients with either finding. Both occurred mostly in patients without documented stones (Supplementary Table S10).

### Consequences of a genetic diagnosis

Of 398 diagnosed patients with a clinical record, followed for a median of 31 months after the report (interquartile range 24–41), the notes mentioned the genetic result in 238 (60%). At least one consequence linked to the result was documented in 98 (25%; 95% CI 21–29%): a management change in 62 (16%) and a consequence for relatives or family planning in 60 (15%) (Supplementary Table S11; Supplementary Figure S5). Most often, testing or counselling of relatives was recommended (55 patients), new screening or a referral was arranged (27), mostly for hearing or the eyes, and a treatment was started (24) or stopped or not started (12). The first consequence followed a median of 2 months after the report. After a *PKD1* or *PKD2* diagnosis, the notes recorded a management change in 14/189 (7.4%) and a family consequence in 10/189 (5.3%), compared with 48/209 (23%) and 50/209 (24%) after all other diagnoses (Supplementary Table S11b). Counting also actions documented after the report without a stated reason, 100 (25%) diagnosed patients had a management change.

## Discussion

First-tier exome sequencing established a genetic diagnosis in 36% of 1,127 patients at CeRKiD and in 23% outside cystic kidney disease. The clinical indication determined who received a diagnosis. Crude yield rose during the study, already before the change of capture kit and pipeline, because more patients with cystic kidney disease were tested. Adjusted for indication, yield changed neither over time nor with the capture kit.

Our yield agrees with the pooled estimate of 40% (95% CI 33–47) in a recent meta-analysis of adults with CKD^29^. It is lower than in the Australian national kidney genetics clinic network^8^ and similar to or higher than in recent CKDx cohorts from France, the Netherlands and Australia^10,13,30^. After excluding single heterozygous variants in recessive genes and in *COL4A3* or *COL4A4*, which cause both dominant and recessive disease, 33% of patients (95% CI 30–36%) still had a diagnosis (Supplementary Table S12). Case mix explains part of the differences between cohorts (Supplementary Table S13). Re-weighted to the Australian indication mix, our yield was 42% against their 45.8%. Re-weighted to the indication mix of unselected adults with CKD^7^, it was 26% against 9.3%, so the remaining gap reflects stronger clinical selection within each indication. As in a Spanish multicentre cohort^31^, *PKD1*, *PKD2* and type IV collagen genes predominated, and the *PKD1*-to-*PKD2* ratio was 3.2 compared with 3.9 in the meta-analysis^29^, so our referral pathway captures the common monogenic kidney diseases. The main divergence concerns tubular disorders, for which the meta-analysis reported a yield of 49%. Our tubulopathy indication consisted mostly of stone formers, whose yield (18%) was low at all ages and matched the meta-analysis estimate of 16% for nephrolithiasis. Yield was also low in CAKUT (8.6%), which had the lowest yield of all indications in the Australian, Spanish and Irish kidney genetics clinics^8,14,31^.

Type IV collagen genes were involved in 96 (24%) diagnosed patients, and 33 (34%) of these carried a single heterozygous *COL4A3* or *COL4A4* variant. Such variants are carried by about 1 in 100 people^32^, and their penetrance is incomplete^33,34^. Patients with two or more *COL4A3* or *COL4A4* variants were older (median 59.9 vs 39.2 years) and more often on KRT (4/8 vs 4/31). A single heterozygous type IV collagen variant in an adult therefore needs a matching phenotype, such as persistent haematuria, or segregation to be regarded as causal. Among *COL4A5* diagnoses, 20/54 (37%) involved p.(Gly624Asp), the predominant European founder allele, associated with milder disease^35,36^. KRT was recorded in 0/7 male carriers and in 9/19 men with other *COL4A5* variants (Supplementary Table S14).

Yield fell with age in cystic kidney disease, possibly because older patients more often have cysts without a monogenic cause, but not significantly in the other indications (Supplementary Figure S4). This agrees with a meta-analysis that argued against restricting testing by age^29^. Not testing patients older than 50 years with adult-onset disease and no documented family history^37^ would have missed 16% of our diagnosed patients with clinical data. *PKD1* or *PKD2* accounted for 28/64 of these, yet without cystic kidney disease the rule still missed 17%, which supports testing without strict selection^16^.

A family history of kidney disease was associated with a genetic diagnosis, as in the meta-analysis and clinic cohorts^10,29,38^. In contrast to earlier reports^2,29^, extrarenal manifestations were not associated with a diagnosis after adjustment for indication, age, sex, capture kit and the other characteristics. One reason is that they often belonged to the suspected kidney disease. In cystic kidney disease, the yield was 82% with and 74% without liver involvement (Supplementary Table S7). In glomerulopathy, the higher yield with hearing loss rested on few patients (14/26 [54%] vs 74/227 [33%] without). KRT was associated with a diagnosis only after adjustment for indication, consistent with more penetrant disease within indications. Within glomerulopathy, haematuria was the clearest pointer to type IV collagen disease among referred patients.

CNVs were primary findings in 8.7% of diagnosed patients, similar to the 7–10% in French and Spanish cohorts^10,31^. A systematic review found CNVs across kidney phenotypes^9^, and exome analysis without CNV calling would have missed a relevant share of diagnoses.

Most diagnoses matched the clinical question, also after exomes were analysed in a broad gene panel, so diagnoses outside the suspected disease group were rare rather than missed by design (Supplementary Methods). Concordance between the clinical question and the diagnosis does not validate the clinical selection independently. The ordered panel determined the genes analysed first and much of the phenotype information available to the laboratory. In ADPKD, caused mainly by *PKD1* and *PKD2*^39^, 79% of likely pathogenic variants would have been classified as VUS without phenotype-specific evidence (PP4). Structured referral data, including family history and age at onset, could extend this benefit to less specific phenotypes.

A diagnosis had documented consequences for patients and their families. The notes linked a consequence to the result in 25% of diagnosed patients and in 37% of those with a diagnosis other than *PKD1* or *PKD2*. In ADPKD, the diagnosis is primarily established clinically. Genetic confirmation can still inform management, because the genotype helps to predict rapid progression, which is an indication for specific treatment such as tolvaptan^40^. In a comparable Irish kidney genetics clinic, among diagnosed patients without a *PKD1* or *PKD2* diagnosis, a genetic diagnosis changed treatment in 17% and made a diagnostic kidney biopsy unnecessary in 8%^14^. Our shares are lower bounds, because the notes mentioned the genetic result in only 60% of diagnosed patients. Recording the result and its consequences in a structured form would make the benefit of testing measurable in routine care.

Several limitations should be considered. Our retrospective data come from a single tertiary care clinic with limited ethnic heterogeneity and apply to phenotype-driven referral. Most patients with CKDx were studied in the separately reported transplant waitlist cohort, and polycystic kidney disease was tested externally until early 2023. Clinical characteristics, including the indication and extrarenal manifestations, were taken from routine records, so undocumented features may have been missed (Supplementary Table S15). Consequences of a diagnosis were counted only if the notes recorded them and linked them to the result, so they are minimum estimates. Finally, the workflow changed during the study. Only the second capture kit covers the *MUC1* VNTR^20^, which may have lowered the ADTKD yield with the first capture kit. Only the second capture kit also allowed analysis of mitochondrial DNA at diagnostic quality, so these gaps of the initial testing may have led us to slightly underestimate the diagnostic yield.

In conclusion, first-tier exome sequencing at CeRKiD, an academic centre for the diagnosis and treatment of rare kidney diseases, establishes a diagnosis in more than one in three patients in routine care, and the notes recorded consequences for patients or relatives in 25% of those diagnosed. Clinical indication and phenotype predict a diagnosis, and the exome workflow does not. This argues for structured referral pathways and CNV-aware exome analysis as the standard of care in suspected monogenic kidney disease.

## Data Availability

The genetic and clinical data underlying this article cannot be shared publicly to protect the privacy of the patients.

## Acknowledgments

We thank the CeRKiD team, Andreas Weimann (Labor Berlin – Charité Vivantes), and Stefan Mundlos and Malte Spielmann (Institute of Medical Genetics and Human Genetics, Charité – Universitätsmedizin Berlin) for their support.

During the preparation of this work the authors used Claude (Anthropic) to assist with software development, data-analysis scripting, figure generation, literature searches, summarisation of full-text articles and verification of references and cited statements, and to support language refinement and clarity of expression in the manuscript. After using this tool, the authors reviewed and edited the content as needed and take full responsibility for the content of the publication.

## Author Contributions

JH, KUE and BP conceived and designed the study. GE collected and curated clinical and genetic data and drafted the manuscript. SS performed variant interpretation and case review, curated data and wrote the manuscript. JG, SSa and AAP analysed diagnostic exome data and interpreted variants. GHvdC, FB, FK, ES, MMK, MAA, ESc, NR and UIS provided clinical data and patient cases. MAA also reviewed and edited the manuscript. DM and JT provided clinical expertise and reviewed the manuscript. JPL contributed to the data analysis. UIS acquired funding and reviewed the manuscript. KUE provided resources and clinical expertise, acquired funding and reviewed the manuscript. JH established the kidney genetics clinic, provided clinical expertise, acquired funding, supervised the project and reviewed and edited the manuscript. BP supervised the laboratory diagnostics, developed the analysis code, performed the data analysis, supervised the project and wrote and edited the manuscript. BP and GE contributed equally. All authors read and approved the final manuscript.

## Supplementary Material

Supplementary material is available online with this preprint.

