## Supplementary Methods, Figures and Tables for "Real-world diagnostic yield and genetic spectrum of clinical exome sequencing in a large national kidney genetics clinic"

#### Cohort definition

Exome orders were eligible if the sample was received between May 2021 and May 2025 and the order came from the kidney genetics clinic at CeRKiD or from paediatric nephrology. Of 1,454 orders, 77 lacked a documented in-house presentation. Individuals were identified by their identifier in TBase, the clinic’s electronic patient record[1], or, when absent, by name and date of birth. We excluded participants of the KTx Waitcomp study, identified from the study register, and all other individuals whose exome was ordered by the study clinic (206 exomes, 204 individuals in total). Of these, 12 had their exome ordered by the study clinic but were not enrolled. Orders from paediatric nephrology (41 exomes, 40 children) were excluded. Most of these children had no record in TBase. Repeat exomes (3) were merged.

#### Clinical data before testing

Of the 1,116 patients with a TBase record, 1,109 had coded diagnoses or laboratory values and 1,096 clinical notes dated before testing. Records without a readable date were not used.

Laboratory values were the most recent within 365 days before testing. Kidney replacement therapy (dialysis or kidney transplant) was taken from coded diagnoses and clinical notes. In adults without kidney replacement therapy, the KDIGO G category[2] was derived from serum creatinine with the CKD-EPI 2021 equation[3]. It was not estimated for the 3 patients younger than 18 years. The A category used the urine albumin-to-creatinine ratio or, if albumin was not measured, the protein-to-creatinine ratio. Haematuria was a urine erythrocyte count of at least 23/µL (the laboratory’s upper reference limit) or, without a count, a positive dipstick for blood. In the second model and the referral criteria, haematuria documented in the clinical notes also counted. Nephrotic-range proteinuria was a protein-to-creatinine ratio of at least 3,000 mg/g (albumin-to-creatinine ratio 2,200 mg/g), hypokalaemia a potassium below 3.4 mmol/L and hypomagnesaemia a magnesium below 0.66 mmol/L. Nephrolithiasis counted if coded or recorded in the clinical notes.

Family history of kidney disease, childhood onset (before 18 years), kidney cysts, extrarenal manifestations and the clinical indication at testing were classified from the clinical notes and diagnoses documented before testing. Extrarenal manifestations were hearing, eye, liver, neurodevelopmental or skeletal involvement. Cardiovascular disease, diabetes or pancreatic disease, and gout were recorded but not counted as extrarenal manifestations. A syndromic presentation was at least 3 affected organ systems including the kidney.

If notes and diagnoses were inconclusive, the indication group of the ordered panels was used for single-indication orders (notes 1,002/1,127 [89%], ordered panels 102 [9.1%], unresolved 23 [2.0%]). This combined indication was used for the yield by clinical indication (Supplementary Table S6), the case-mix standardisation (Supplementary Table S13), and the referral criteria (Supplementary Table S8). Concordance and the within-group analysis (Supplementary Table S5) used only indications documented in the notes.

A characteristic counted as present only if documented. The models did not distinguish documented absence from missing documentation. Supplementary Table S15 gives both for each variable.

#### Clinical data after the report

For diagnosed patients, the clinical notes and diagnoses documented after the report of the first diagnostic exome were classified in the same way as those before testing, up to the end of the record extraction (at least 18 months for every patient). We recorded whether the notes mentioned the genetic result and whether it was explained to the patient, and eight consequences of the diagnosis (Supplementary Table S11). A consequence was linked to the result if the notes gave the genetic result as its reason, or if it was decided in the note that communicated the result and justified there by the diagnosed disease. Actions specific to the diagnosed disease that were documented after the report without a stated reason were counted separately. Not counted were treatments continued from before the report, follow-up of complications known before testing, actions with a stated non-genetic reason (for example tolvaptan because of kidney volume) and actions following secondary findings. The diagnosis was compared with the disease suspected before testing as matching it (confirmed or refined), a different disease, or a diagnosis without a specific prior suspicion. Sensitivity analyses were restricted to patients followed for at least 24 months (management change 45/309 [15%], family consequence 43/309 [14%]) and to patients whose notes mentioned the result (management change 62/238 [26%]).

#### Exome sequencing and bioinformatics

Genomic DNA was extracted from peripheral blood. In the first workflow (first capture kit, samples received until February 2024), reads were aligned to GRCh37 and variants called with an in-house pipeline at Labor Berlin following GATK best practices[4], and indication panels were analysed in SeqNext (JSI Medical Systems GmbH, Ettenheim, Germany). In the second workflow (second kit, samples received from February 2024, when both kits were in use), alignment to GRCh38, variant calling and analysis used varfeed and the varvis software-as-a-service platform (Limbus Medical GmbH, Rostock, Germany). Regions of interest were coding exons with flanking intronic sequence, and the limit of detection was an allele fraction of 10% at a coverage of at least 20×.

In the first workflow, CNVs were assessed in SeqNext by exon-wise dosage analysis of the ordered indication panels, which detects intragenic deletions and duplications and larger ones spanning panel genes. Later in this period, CNV calls from the pipeline were also reviewed in Franklin (Genoox, Tel Aviv, Israel).

The first kit gives only off-target mitochondrial reads and does not cover the *MUC1* VNTR, so both were analysed routinely only with the second kit, the VNTR from November 2024. These components therefore covered only part of the cohort: 506 (45%) patients were analysed with the second workflow and 228 (20%) in the period of routine *MUC1* genotyping. Among diagnosed patients, 1 had a *MUC1* VNTR diagnosis and 0 a mitochondrial DNA diagnosis.

From April 2024, sample identity was verified with a single-nucleotide polymorphism tracking panel (EasySeq Human Exome Sample Tracking, NimaGen, Nijmegen, The Netherlands).

#### Variant interpretation

In the first workflow, exome-wide analysis, when performed, used tools that changed over time, including the free version of Franklin and Exomiser[5].

The analysis step at which a diagnosis was made was not recorded in the first workflow. In the second, we took it as the narrowest gene panel in which the reported gene was assessed: of 225 diagnoses, 205 (91%) were made in an ordered indication panel, 19 (8.4%) only in the MorbidGenes step and 0 only exome-wide. For 1, the step was not recorded. In 8/209 (3.8%) diagnosed patients, every diagnosis with a recorded step was made in the MorbidGenes step.

Variants were prioritised by laboratory scientists. From April 2024, the independent second review before reporting was by a senior scientist, a physician or a biologist. Before then, it was not routine.

Variants explaining the phenotype were reported as primary findings and other reportable variants as additional findings. Additional findings are not comparable between the workflows. The first also reported heterozygous carrier status for recessive disorders and risk alleles in genes outside the ordered panels. The second reported carrier status only for genes of the ordered indication panels, not for genes of the MorbidGenes step. Secondary findings in the genes of the ACMG SF list, in the version current at reporting (most recently v3.3[6]), were reported separately and only with the patient’s explicit consent under the German Genetic Diagnostics Act. They are not part of this study.

#### Case status and diagnosis

Each case was assigned a laboratory status of solved, most likely solved, partially solved or unsolved. No patient in this cohort was partially solved. A patient was diagnosed if the status was one of the first three and at least one primary finding was pathogenic or likely pathogenic. A VUS reported as primary finding in a further gene did not count as a diagnosis.

#### Clinical indication groups

Referring physicians selected one or more indication-specific virtual sub-panels. Sub-panels were mapped to ten clinical indication groups: glomerulopathy, tubulopathy or nephrolithiasis, cystic kidney disease, the broad panel for chronic kidney disease (CKD) of unexplained cause (CKDx panel)[7], complement-mediated kidney disease, CAKUT, nephronophthisis-related ciliopathy, ADTKD, monogenic hypertension and other. Particularly early in the study, the ordered panels were often the only documented clinical question. The CKDx panel was designed for the KTx Waitcomp study but could be ordered without listing for transplantation. Patients tested with it here did not meet the study’s inclusion criteria. This panel and rare non-kidney panels do not define a specific suspected disease group.

#### Concordance with the clinical question

A diagnosis was concordant if the disease group of at least one diagnosed gene matched the clinical question (Supplementary Figure S3). *HNF1B* matched more than one question (see Disease groups of diagnosed genes). CKDx and other indications without a specific suspected disease group were not assessed. Agreement between the clinical question in the notes and the ordered panel was summarised by Cohen’s κ. As a check without indication labels, we recorded how often the defining feature of each major disease group was documented before testing in patients diagnosed with a gene of that group. The features were kidney cysts, haematuria in the notes or on urinalysis, and nephrolithiasis. They were documented in 201/216 (93%) with a cystic, 68/108 (63%) with a glomerular and 39/59 (66%) with a tubular diagnosis.

To describe how often the genetic diagnosis refined the clinical question within the same disease group, we counted patients whose diagnosis involved none of the core genes for the question documented in the notes. Core genes were *PKD1* and *PKD2* for cystic kidney disease, *COL4A3*, *COL4A4* and *COL4A5* for glomerulopathy, and *UMOD*, *MUC1*, *REN*, *SEC61A1* and *HNF1B* for ADTKD. We recorded whether the diagnosed gene still belonged to the suspected disease group (Supplementary Table S5).

The ADPKD spectrum now includes several genes beyond *PKD1* and *PKD2* that are associated with milder or later-onset cystic disease[8–10]. We therefore also listed all diagnoses in these genes with age at testing, whatever the clinical question, and counted how many of these patients had kidney cysts and liver involvement documented before testing. *SEC63* is primarily a gene for polycystic liver disease[8], and the cystic kidney disease panel is also ordered for that indication. In patients with a *SEC63* diagnosis, the liver involvement documented before testing was polycystic liver disease. ClinGen classified some of these genes for ADPKD (definitive or strong) only during the study period. For these genes, we counted the diagnoses reported before that classification.

#### Phenotype-specific evidence in *PKD1* and *PKD2* classification

In the second workflow, the ACMG/AMP criteria were recorded for each classified variant. ClinGen guidance weights phenotype-specific evidence (PP4) by how specific the phenotype is for the gene[11]. To estimate its effect, ACMG/AMP classes of single-nucleotide variants were recomputed from the recorded criteria on the Bayesian point scale[12] (pathogenic at least 10 points, likely pathogenic 6–9, VUS 0–5), with and without PP4. The point scale reproduced 117/117 (100%) recorded classes. Variants without recorded criteria were not assessed.

#### Type IV collagen findings

Diagnoses involving *COL4A3*, *COL4A4* or *COL4A5* were grouped by the reported genotype: a hemizygous or heterozygous *COL4A5* variant, one or several variants in *COL4A3* or *COL4A4*, or variants in more than one of these genes. The phase of several variants in the same gene was not determined systematically.

In patients with clinical data, the phenotype at testing was summarised by genotype. Adjusted for age, we compared eGFR in adults without kidney replacement therapy between men with a hemizygous and women with a heterozygous *COL4A5* variant (linear regression), and kidney replacement therapy between patients with two or more variants and those with one variant in *COL4A3* or *COL4A4* (logistic regression). Carriers of *COL4A5* p.(Gly624Asp), the predominant founder allele in Central and Eastern Europe, which causes a milder X-linked Alport syndrome with kidney failure in midlife[13–15], were compared descriptively with patients carrying other *COL4A5* variants, separately for men and women. Findings were described as reported (Supplementary Table S14).

#### Protein positions of variants

Primary findings of diagnosed patients in *PKD1*, *PKD2*, *COL4A5*, *COL4A3* and *COL4A4* were placed on the MANE Select proteins (NP_001009944.3, NP_000288.1, NP_203699.1, NP_000082.2 and NP_000083.3) with domain annotations from UniProt release 2026_04. For *COL4A5*, the features of the canonical entry were mapped onto the matching isoform (P29400-2). The reference residue of each of the 197 protein changes matched the protein sequence (Supplementary Figure S2).

#### Disease groups of diagnosed genes

The Kidney-Genetics database (https://kidney-genetics.org)[16] assigns each gene a clinical group by scoring its Human Phenotype Ontology annotations against kidney disease categories. The authors reviewed all assignments and departed from the database in three ways.

First, ADTKD genes (*UMOD*, *MUC1*, *REN* and *SEC61A1*) form a disease group of their own, as in a comparable cohort[17] and in our indication groups. The database groups *UMOD* and *MUC1* with cystic kidney disease and ciliopathies and *REN* with CAKUT, and does not list *SEC61A1*. *HNF1B* remained with CAKUT, its group in the database, and each diagnosis was counted in one group only. Because *HNF1B* also causes cystic kidney disease and ADTKD, an *HNF1B* diagnosis was regarded as matching a cystic kidney disease or ADTKD question as well as a CAKUT question.

Second, *APRT* and *CLCN5* were grouped with tubulopathies, and *CFHR* genes and loci with complement-mediated kidney disease.

Third, CNVs, which the database does not classify, took the group of the gene or syndrome involved: for example, deletions including *PKD1* were grouped with cystic kidney disease, and 17q12, 16p11.2 and 22q11.2 CNVs with CAKUT.

#### Statistical analysis

The multivariable logistic regression included indication groups with at least 10 single-indication orders and at least one diagnosed and one undiagnosed patient, with glomerulopathy, a large indication of intermediate yield, as reference. Heterogeneity across indications was tested in groups of the same minimum size. The second model added a family history of kidney disease, extrarenal manifestations, onset in childhood, kidney replacement therapy and haematuria in patients with clinical data. Discrimination was summarised by the AUC with a bootstrap percentile CI and corrected for optimism with 200 bootstrap resamples (Harrell’s method), and calibration by the bootstrap calibration slope.

In adults without kidney replacement therapy whose diagnosis involved only *PKD1* or only *PKD2*, eGFR was compared between *PKD1* and *PKD2* by linear regression adjusted for age.

Exploratory associations within indications were adjusted for age and sex, pooled across indications with the Mantel–Haenszel method, and corrected for multiple testing with the Benjamini–Hochberg method across all tests performed within an indication. To test whether the association of age with yield depended on autosomal dominant polycystic kidney disease, we computed yield by age and the odds ratio per decade separately for orders that included the cystic kidney disease indication, for all other orders, and for patients without a *PKD1* or *PKD2* diagnosis. This last group is selected by the test result and is shown for comparison only (Supplementary Figure S4).

Sensitivity analyses included the possible diagnoses, and excluded single heterozygous variants in genes annotated only with autosomal recessive inheritance in the Human Phenotype Ontology and single heterozygous variants in *COL4A3* or *COL4A4*, which are common in the general population[18].

Among diagnosed stone formers, we counted the diagnoses that rested only on single heterozygous findings in genes with autosomal recessive inheritance, without changing their status (Supplementary Table S10). They were split into three sets. The first comprised monoallelic *SLC34A1*, *CYP24A1* or *SLC9A3R1* variants and *SLC7A9* p.(Ala182Thr), for which Münch et al. found no biochemical effect and questioned a causal role in adult stone disease[19]. For *SLC7A9*, only this common variant was questioned, so other single *SLC7A9* variants were not in this set. The second comprised other genes annotated only as autosomal recessive, and the third genes annotated as both autosomal dominant and recessive.

To compare yields across cohorts with a different case mix, our yield by clinical indication at testing was re-weighted to the indication mix of published cohorts[17,20–23] (direct standardisation, normal-approximation CI). Conversely, the published yields per indication of these cohorts and of a meta-analysis[24] were applied to our patients to give the ratio of observed to expected diagnoses (indirect standardisation; Supplementary Table S13). Each comparator category was matched to the closest indication group or groups here. Categories without a counterpart in this cohort, such as diabetic nephropathy, were counted with a yield of zero.

Analyses used Python 3.11 with pandas, SciPy and statsmodels.

#### Turnaround and potential clinical relevance

Turnaround was the interval from sample receipt in the laboratory to the date of the report for the first exome of each patient. It excludes transport of the sample and signing and sending of the report. Exomes with a missing date, a report dated before receipt or a report dated on the day of receipt were excluded (18 exomes; Supplementary Table S1). Exomes per diagnosis is the reciprocal of the diagnostic yield.

To indicate for how many patients a diagnosis could matter beyond their own care, we counted diagnosed women aged 18–44 years at testing, for whom reproductive counselling may be relevant. We also counted diagnosed patients on dialysis or with a kidney transplant at testing, for whom the diagnosis may inform the evaluation of related living donors. These are counts of potential relevance. Documented consequences are described under Clinical data after the report.

#### Referral criteria

We applied published referral criteria to the patients with clinical data, so the results describe how many diagnoses each criterion would have captured among referred and tested patients, not its yield in an unselected population (Supplementary Table S8). A criterion was met if it was documented before testing. An undocumented family history was analysed as a separate category, not as absent. Cumulative combinations of family history, childhood onset and extrarenal manifestations followed the potential indications listed by KDIGO[25]. We added kidney cysts and haematuria as markers of disease categories with a high prevalence of monogenic disease. For the recommendation of Knoers et al.[26], patients older than 50 years at testing without childhood onset or a documented family history counted as not tested. Age at testing replaced the exact age at onset, which was recorded only as childhood or adult onset. The rule was also applied without orders that included the cystic kidney disease indication. The ERA consensus statement that genetic testing is increasingly regarded as standard in CKDx before 60 years[7] was applied to patients with this clinical indication younger than 60 years at testing.

### Supplementary Tables

**Supplementary Table S1.** Turnaround of the first exome, exomes per diagnosis and diagnosed patients for whom the diagnosis is potentially relevant beyond their own care. Kit and pipeline changed for samples received from February 2024. Kidney replacement therapy in diagnosed patients with clinical data.

| Measure | Value |
| --- | --- |
| Turnaround of the index exome, sample receipt to report | |
| Exomes with valid dates, n | 1,109 |
| Excluded, receipt or report date missing | 6 |
| Excluded, report dated before receipt | 6 |
| Excluded, report dated on the day of receipt | 6 |
| Median [IQR], days | 28 [22–36] |
| 90th centile; maximum, days | 45; 426 |
| Reported within 4 weeks, n (%) | 568 (51%) |
| Reported within 8 weeks, n (%) | 1,060 (96%) |
| Reported within 12 weeks, n (%) | 1,095 (99%) |
| In-house pipeline (samples until February 2024), median [IQR], days (n) | 33 [27–40] (604) |
| varvis (samples from February 2024), median [IQR], days (n) | 22 [19–29] (505) |
| Exomes per diagnosis (patients / diagnosed patients) | 2.8 |
| Diagnosed patients, n | 402 |
| Women aged 18–44 years at testing (reproductive counselling), n (%) | 118 (29%) |
| Kidney replacement therapy at testing (related-donor evaluation), n/N with clinical data (%) | 58/396 (15%) |
| Dialysis | 14 (3.5%) |
| Kidney transplant | 44 (11%) |

**Supplementary Table S2.** Diagnostic yield by clinical indication (single-indication orders) with case status and Wilson 95% CIs. CKDx, chronic kidney disease of unexplained cause.

| Indication group | Tested, n | Share, % | Solved, n | Most likely solved, n | Diagnostic, n | Yield, % (95% CI) |
| --- | ---: | ---: | ---: | ---: | ---: | ---: |
| Glomerulopathy | 255 | 26 | 89 | 0 | 89 | 35 (29–41) |
| Tubulopathy / nephrolithiasis | 272 | 28 | 55 | 1 | 56 | 21 (16–26) |
| Cystic kidney disease | 262 | 27 | 200 | 1 | 201 | 77 (71–81) |
| CKDx panel | 28 | 2.9 | 8 | 0 | 8 | 29 (15–47) |
| Complement-mediated kidney disease | 77 | 7.8 | 8 | 0 | 8 | 10 (5.4–19) |
| CAKUT | 35 | 3.6 | 3 | 0 | 3 | 8.6 (3.0–22) |
| Nephronophthisis-related ciliopathy | 22 | 2.2 | 4 | 0 | 4 | 18 (7.3–39) |
| ADTKD | 13 | 1.3 | 8 | 0 | 8 | 62 (36–82) |
| Monogenic hypertension | 8 | 0.8 | 0 | 0 | 0 | 0 (0–32) |
| Other | 9 | 0.9 | 0 | 0 | 0 | 0 (0–30) |
| Multi-indication orders | 146 | — | 25 | 0 | 25 | 17 (12–24) |
| All patients | 1,127 | — | 400 | 2 | 402 | 36 (33–39) |

**Supplementary Table S3.** All diagnosed genes and CNV loci with the number of diagnoses, disease group and Kidney-Genetics evidence tier.

| Gene/locus | Diagnoses, n | Gene group | Kidney-Genetics evidence tier |
| --- | ---: | --- | --- |
| *PKD1* | 146 | Cystic kidney disease / ciliopathy | comprehensive support |
| *COL4A5* | 54 | Glomerulopathy | comprehensive support |
| *PKD2* | 46 | Cystic kidney disease / ciliopathy | comprehensive support |
| *COL4A3* | 23 | Glomerulopathy | comprehensive support |
| *COL4A4* | 20 | Glomerulopathy | comprehensive support |
| *SLC3A1* | 14 | Tubulopathy / nephrolithiasis | comprehensive support |
| *IFT140* | 10 | Cystic kidney disease / ciliopathy | comprehensive support |

| Gene/locus | Diagnoses, n | Gene group | Kidney-Genetics evidence tier |
| --- | ---: | --- | --- |
| *SLC12A3* | 10 | Tubulopathy / nephrolithiasis | comprehensive support |
| *UMOD* | 8 | ADTKD | comprehensive support |
| *SLC7A9* | 7 | Tubulopathy / nephrolithiasis | comprehensive support |
| *SEC63* | 6 | Cystic kidney disease / ciliopathy | comprehensive support |
| *SLC34A3* | 6 | Tubulopathy / nephrolithiasis | comprehensive support |
| *PKHD1* | 5 | Cystic kidney disease / ciliopathy | comprehensive support |
| *AGXT* | 4 | Tubulopathy / nephrolithiasis | comprehensive support |
| *INF2* | 4 | Glomerulopathy | comprehensive support |
| *WT1* | 3 | Glomerulopathy | comprehensive support |
| *ALG8* | 2 | Cystic kidney disease / ciliopathy | comprehensive support |
| *APRT* | 2 | Tubulopathy / nephrolithiasis | comprehensive support |
| *CYP24A1* | 2 | Tubulopathy / nephrolithiasis | comprehensive support |
| del 16p13.3 | 2 | Cystic kidney disease / ciliopathy | not in Kidney-Genetics |
| *HNF1B* | 2 | CAKUT | comprehensive support |
| *HOGA1* | 2 | Tubulopathy / nephrolithiasis | comprehensive support |
| *KCNJ1* | 2 | Tubulopathy / nephrolithiasis | comprehensive support |
| *PHEX* | 2 | Tubulopathy / nephrolithiasis | comprehensive support |
| *ABCC8* | 1 | Tubulopathy / nephrolithiasis | multi source support |
| *ALG6* | 1 | Other / non-kidney | preliminary evidence |
| *ALPL* | 1 | Tubulopathy / nephrolithiasis | comprehensive support |
| *ATP6V1B1* | 1 | Tubulopathy / nephrolithiasis | comprehensive support |
| *CD46* | 1 | Complement-mediated kidney disease | comprehensive support |
| *CENPF* | 1 | CAKUT | comprehensive support |
| *CFH* | 1 | Complement-mediated kidney disease | comprehensive support |
| *CFHR5* | 1 | Complement-mediated kidney disease | comprehensive support |
| *CFI* | 1 | Complement-mediated kidney disease | comprehensive support |
| *CLCN5* | 1 | Tubulopathy / nephrolithiasis | comprehensive support |
| *COL2A1* | 1 | Other / non-kidney | preliminary evidence |
| *COQ8B* | 1 | Glomerulopathy | comprehensive support |
| *DOCK11* | 1 | Glomerulopathy | minimal evidence |
| del 16p11.2 | 1 | CAKUT | not in Kidney-Genetics |
| dup 22q11.2 | 1 | CAKUT | not in Kidney-Genetics |
| dup 17q12 | 1 | CAKUT | not in Kidney-Genetics |
| *FAN1* | 1 | Cystic kidney disease / ciliopathy | comprehensive support |
| *GJB2* | 1 | Other / non-kidney | preliminary evidence |
| *GLA* | 1 | Glomerulopathy | comprehensive support |
| *IFT172* | 1 | Cystic kidney disease / ciliopathy | comprehensive support |
| *LCAT* | 1 | Glomerulopathy | comprehensive support |
| *LMX1B* | 1 | Glomerulopathy | comprehensive support |
| *MUC1* | 1 | ADTKD | comprehensive support |
| *MYH9* | 1 | Glomerulopathy | comprehensive support |
| *NEK8* | 1 | Cystic kidney disease / ciliopathy | comprehensive support |
| *NPHP1* | 1 | Cystic kidney disease / ciliopathy | comprehensive support |
| *NPHP1/MALL* | 1 | Cystic kidney disease / ciliopathy | not in Kidney-Genetics |
| *NPHP3* | 1 | Cystic kidney disease / ciliopathy | comprehensive support |
| *NPHS2* | 1 | Glomerulopathy | comprehensive support |
| *OFD1* | 1 | Cystic kidney disease / ciliopathy | comprehensive support |
| *PRKCSH* | 1 | Cystic kidney disease / ciliopathy | comprehensive support |
| *SI* | 1 | Tubulopathy / nephrolithiasis | established support |
| *SLC2A9* | 1 | Tubulopathy / nephrolithiasis | comprehensive support |
| *SLC34A1* | 1 | Tubulopathy / nephrolithiasis | comprehensive support |
| *SLC36A2* | 1 | Tubulopathy / nephrolithiasis | established support |
| *SLC4A1* | 1 | Tubulopathy / nephrolithiasis | comprehensive support |
| *TBC1D8B* | 1 | Glomerulopathy | comprehensive support |
| *TREX1* | 1 | Glomerulopathy | preliminary evidence |
| *VHL* | 1 | Kidney neoplasia | comprehensive support |

**Supplementary Table S4.** Primary and additional findings by ACMG/AMP classification and variant type, and zygosity of primary findings.

| Characteristic | Primary findings (n = 521) | Additional findings (n = 235) |
|---|---:|---:|
| Variants, n | 521 | 235 |
| Patients with ≥1 variant, n | 441 | 181 |
| ACMG class: Pathogenic | 240 (46%) | 19 (8.1%) |
| ACMG class: Likely pathogenic | 208 (40%) | 27 (11%) |
| ACMG class: VUS | 70 (13%) | 167 (71%) |
| ACMG class: Risk factor | 3 (0.6%) | 22 (9.4%) |
| Variant type: SNV | 477 (92%) | 222 (94%) |
| Variant type: CNV | 44 (8.4%) | 13 (5.5%) |
| Zygosity: heterozygous | 459 (88%) | — |
| Zygosity: hemizygous | 32 (6.1%) | — |
| Zygosity: homozygous | 30 (5.8%) | — |

**Supplementary Table S5.** Diagnoses that refined the clinical question documented before testing (descriptive; diagnoses as reported). First table: patients whose diagnosis involved none of the core genes for their clinical question, and whether it fell within the suspected disease group. Second table: diagnoses in ADPKD genes beyond *PKD1* and *PKD2* (20/210 (9.5%) patients with a diagnosis in an ADPKD gene), with *PKD1* or *PKD2* for comparison; age at testing and documented features are given for genes with at least 3 patients. Cystic question, patients tested with a cystic kidney disease question; ClinGen classification, classification of the gene for ADPKD, made during the study period for some genes, with the number of diagnoses reported before it. Not documented does not mean absent. Third table: diagnosed patients with kidney cysts documented before testing whose diagnosis involved no cystic kidney disease or ciliopathy gene.

| Clinical question | Core genes | Diagnosis outside the core genes, n/N (%) | Of these, within the suspected disease group, n | Diagnosed genes (patients, n) |
|---|---|---:|---:|---|
| Cystic kidney disease | *PKD1*, *PKD2* | 24/203 (12%) | 24 | *IFT140* 8, *SEC63* 6, *PKHD1* 3, del 16p13.3 2, *ALG8* 1, *HNF1B* 1, *IFT172* 1, *NEK8* 1, *PRKCSH* 1, *VHL* 1 |
| Glomerulopathy | *COL4A3*, *COL4A4*, *COL4A5* | 13/77 (17%) | 10 | *INF2* 3, *WT1* 3, *ABCC8* 1, *APRT* 1, *CLCN5* 1, *COQ8B* 1, *DOCK11* 1, *MYH9* 1, *NPHS2* 1, *PKD2* 1 |
| ADTKD | *UMOD*, *MUC1*, *REN*, *SEC61A1*, *HNF1B* | 1/7 (14%) | 0 | *COL4A5* 1 |

| Gene | Patients, n | Median age, years (range) | Cystic question, n | Kidney cysts, n | Liver involvement, n | ClinGen classification (date) | Reported before, n |
|---|---:|---:|---:|---:|---:|---|---:|
| *PKD1* or *PKD2* | 190 | 44 | — | — | — | — | — |
| *IFT140* | 10 | 62 (37–79) | 8 | 9 | 1 | Definitive (9 April 2024) | 5 |
| *SEC63* | 6 | 49 (36–60) | 6 | 2 | 6 | — | — |

| Gene | Patients, n | Median age, years (range) | Cystic question, n | Kidney cysts, n | Liver involvement, n | ClinGen classification (date) | Reported before, n |
|---|---:|---:|---:|---:|---:|---|---:|
| *ALG8* | 2 | — | — | — | — | Definitive (10 March 2025) | 1 |
| *NEK8* | 1 | — | — | — | — | Strong (8 January 2024) | 0 |
| *PRKCSH* | 1 | — | — | — | — | — | — |

| Patients, n/N (%) | Diagnosed genes (patients, n) |
|---|---|
| 30/231 (13%) | *COL4A5* 11, *COL4A3* 3, *APRT* 2, *HNF1B* 2, *SLC34A3* 2, *CFH* 1, *COL2A1* 1, *COQ8B* 1, *CYP24A1* 1, del 16p11.2 1, *INF2* 1, *KCNJ1* 1, *MYH9* 1, *SLC3A1* 1, *WT1* 1 |

**Supplementary Table S6.** Diagnostic yield by the clinical indication at testing, classified from the clinical notes or, if these were inconclusive, from the ordered panels (1,104 of 1,127 patients). CKDx, chronic kidney disease of unexplained cause.

| Clinical indication at testing | Patients, n | Share, % | Diagnostic, n | Yield, % (95% CI) |
|---|---:|---:|---:|---:|
| Glomerulopathy | 277 | 25 | 93 | 34 (28–39) |
| Tubulopathy / nephrolithiasis | 289 | 26 | 56 | 19 (15–24) |
| Cystic kidney disease | 289 | 26 | 210 | 73 (67–77) |
| CKDx | 90 | 8.2 | 11 | 12 (7.0–21) |
| Complement-mediated kidney disease | 68 | 6.2 | 7 | 10 (5.1–20) |
| CAKUT | 39 | 3.5 | 5 | 13 (5.6–27) |
| Nephronophthisis-related ciliopathy | 11 | 1.0 | 3 | 27 (9.7–57) |
| ADTKD | 14 | 1.3 | 8 | 57 (33–79) |
| Monogenic hypertension | 13 | 1.2 | 0 | 0 (0–23) |
| Other | 14 | 1.3 | 1 | 7.1 (1.3–31) |

**Supplementary Table S7.** Clinical characteristics documented before testing and diagnostic yield in the 1,116 patients with clinical data. Yields are crude. Odds ratios are from multivariable logistic regression of 960 single-indication orders, adjusted for indication, age per decade, sex, capture kit and the other characteristics. Discrimination of the base and second model in the same patients: AUC 0.79 and 0.81 (bootstrap CI 0.79–0.84), optimism-corrected 0.78 and 0.80, calibration slope 0.92. Comparison group: characteristic documented absent or not documented. Indented rows (exploratory): each organ system replaced the composite in the same model. $q$, Benjamini–Hochberg-adjusted $P$ across the organ systems. The last two indented rows give the yield with and without the organ system within single-indication orders of the indication in which it belongs to the suspected disease. Syndromic presentations were rare in patients with clinical data (52/1,116 [4.7%]), with a yield of 26/52 (50%) (adjusted odds ratio 3.02, CI 1.52–6.02).

| Clinical characteristic before testing | Patients, n (%) | Yield if present, % | Yield if not documented as present, % | Adjusted OR (95% CI) | $P$ | $q$ |
| --- | --- | --- | --- | --- | --- | --- |
| Family history of kidney disease | 425 (38%) | 51 | 26 | 1.91 (1.38–2.66) | <0.001 | — |
| Extrarenal manifestations | 343 (31%) | 42 | 33 | 1.23 (0.87–1.73) | 0.24 | — |
| Hearing | 50 (4.5%) | 44 | 35 | 1.82 (0.91–3.65) | 0.09 | 0.31 |
| Eye | 87 (7.8%) | 31 | 36 | 1.28 (0.68–2.39) | 0.44 | 0.71 |
| Liver | 184 (16%) | 53 | 32 | 1.54 (0.99–2.38) | 0.053 | 0.31 |
| Neurodevelopmental | 25 (2.2%) | 32 | 36 | 0.59 (0.20–1.72) | 0.33 | 0.66 |
| Skeletal | 53 (4.7%) | 30 | 36 | 1.07 (0.53–2.15) | 0.86 | 0.86 |
| Cardiovascular (comorbidity, not counted) | 206 (18%) | 31 | 37 | 1.08 (0.70–1.68) | 0.73 | 0.83 |
| Diabetes or pancreas (comorbidity, not counted) | 112 (10%) | 21 | 37 | 0.63 (0.35–1.13) | 0.12 | 0.31 |
| Gout (comorbidity, not counted) | 25 (2.2%) | 36 | 36 | 1.30 (0.47–3.58) | 0.61 | 0.81 |
| Liver, within cystic kidney disease | 94 (36%) | 82 | 74 | — | — | — |
| Hearing, within glomerulopathy | 26 (10%) | 54 | 33 | — | — | — |
| Childhood onset | 161 (14%) | 50 | 33 | 2.46 (1.53–3.94) | <0.001 | — |
| Kidney replacement therapy | 189 (17%) | 31 | 37 | 1.83 (1.12–2.97) | 0.015 | — |
| Haematuria | 385 (34%) | 32 | 38 | 1.07 (0.76–1.51) | 0.68 | — |

**Supplementary Table S8.** Published referral criteria applied to the referred patients (definitions in the Supplementary Methods). Selected, patients meeting the criterion, who would be tested; diagnoses captured, share of all diagnoses of the population in the block header found among selected patients. CKDx, chronic kidney disease of unexplained cause.

| Selection criterion | Patients selected, n (%) | Diagnoses captured, n (% of diagnoses; 95% CI) | Yield if selected, % (95% CI) | Yield if not selected, % (95% CI) |
| --- | --- | --- | --- | --- |
| **Patients with clinical data (n = 1,116; 398 diagnosed)** | | | | |
| Family history | 425 (38%) | 217 (55%; 50–59) | 51 (46–56) | 26 (23–30) |
| Family history or childhood onset | 508 (46%) | 248 (62%; 57–67) | 49 (44–53) | 25 (21–28) |
| Family history, childhood onset or extrarenal manifestations | 695 (62%) | 304 (76%; 72–80) | 44 (40–47) | 22 (19–27) |
| Any of these, kidney cysts or haematuria | 901 (81%) | 360 (90%; 87–93) | 40 (37–43) | 18 (13–23) |
| Knoers 2022: not if older than 50 years with adult onset and no family history | 873 (78%) | 334 (84%; 80–87) | 38 (35–42) | 26 (21–32) |
| Same rule, orders without cystic kidney disease (n = 814) | 638 (78%) | 156 (83%; 77–88) | 24 (21–28) | 18 (13–24) |
| **Family history of kidney disease** | | | | |
| Documented | 425 (38%) | 217 (55%; 50–59) | 51 (46–56) | 26 (23–30) |
| Documented absent | 268 (24%) | 54 (14%; 11–17) | 20 (16–25) | 41 (37–44) |
| Not documented | 423 (38%) | 127 (32%; 28–37) | 30 (26–35) | 39 (36–43) |

| Selection criterion | Patients selected, n (%) | Diagnoses captured, n (% of diagnoses; 95% CI) | Yield if selected, % (95% CI) | Yield if not selected, % (95% CI) |
| --- | --- | --- | --- | --- |
| **CKDx (n = 90)** | | | | |
| Knoers 2022: not if older than 50 years with adult onset and no family history | 58 (64%) | 9 (82%; 52–95) | 16 (8.4–27) | 6.2 (1.7–20) |
| ERA CKDx 2025: younger than 60 years | 60 (67%) | 7 (64%; 35–85) | 12 (5.8–22) | 13 (5.3–30) |
| **Age at testing, all patients (n = 1,127)** | | | | |
| 60 years or older | 203 (18%) | 62 (15%; 12–19) | 31 (25–37) | 37 (34–40) |
| 70 years or older | 54 (4.8%) | 14 (3.5%; 2.1–5.8) | 26 (16–39) | 36 (33–39) |

**Supplementary Table S9.** Kidney replacement therapy (KRT) and kidney function before testing in the 960 single-indication orders of the second model. Yield with and without KRT within each indication, crude and pooled (Mantel–Haenszel, homogeneity $P = 0.15$). Yield by KDIGO G category (CKD-EPI 2021, adults without KRT) and A category, with likelihood-ratio tests for adding each category to the second model. CKDx, chronic kidney disease of unexplained cause.

| Characteristic | Patients, n (%) | Yield with KRT or in category, % (95% CI) | Yield without KRT, % (95% CI) |
| --- | --- | --- | --- |
| **Kidney replacement therapy by indication** | | | |
| CAKUT | 9 (26%) | 0 (0–30) | 12 (4.0–29) |
| Nephronophthisis-related ciliopathy | 13 (59%) | 23 (8.2–50) | 11 (2.0–43) |
| Complement-mediated kidney disease | 38 (49%) | 11 (4.2–24) | 10 (4.1–24) |
| Cystic kidney disease | 13 (5.0%) | 92 (67–99) | 76 (70–81) |
| CKDx | 13 (46%) | 23 (8.2–50) | 33 (15–58) |
| Glomerulopathy | 49 (19%) | 47 (34–61) | 32 (26–39) |
| ADTKD | 2 (15%) | 0 (0–66) | 73 (43–90) |
| Tubulopathy / nephrolithiasis | 16 (5.9%) | 38 (18–61) | 20 (15–25) |
| All indications (crude) | 153 (16%) | 33 (26–41) | 40 (37–44) |
| Pooled within indications, Mantel–Haenszel odds ratio | | 1.57 (1.00–2.45) | — |
| **KDIGO G category (adults without KRT)**; likelihood-ratio $P = 0.68$ | | | |
| G1 | 369 | 38 (33–43) | — |
| G2 | 185 | 39 (33–47) | — |
| G3 | 134 | 49 (40–57) | — |
| G4–G5 | 69 | 35 (25–47) | — |
| Not staged (KRT, child or no creatinine) | 203 | 36 (30–43) | — |
| **KDIGO A category**; likelihood-ratio $P = 0.79$ | | | |
| A1 | 409 | 38 (34–43) | — |
| A2 | 250 | 48 (42–55) | — |
| A3 | 197 | 30 (24–37) | — |
| Not measured before testing | 104 | 37 (28–46) | — |

**Supplementary Table S10.** Phenotypes before testing within single-indication glomerulopathy and tubulopathy orders (exploratory). Patients without a laboratory value are shown separately. Odds ratios are adjusted for age and sex, and those for haematuria and nephrotic-range proteinuria also for each other. $q$, Benjamini–Hochberg-adjusted $P$. *COL4A3–5*, share of diagnoses involving type IV collagen genes. Gene counts are diagnoses in the 3 most frequent genes of each subgroup. Yield of stone formers is shown by age at testing and next to the meta-analysis estimates for nephrolithiasis or nephrocalcinosis and for tubulopathies[24]. Diagnoses resting only on single heterozygous findings in recessive genes (Supplementary Methods) made up 13/39 (33%) of diagnosed stone formers. All questioned *SLC7A9* findings are p.(Ala182Thr) (3 of 4 single heterozygous *SLC7A9* findings)[19]. Heterozygous *SLC34A3* variants caused phosphate loss in the same study and were enriched in adult stone formers[27], so they are better regarded as a risk factor than as purely recessive. Whether heterozygous *AGXT* and *SLC36A2* variants contribute to stone disease is debated: in a newborn screening study, parents of *AGXT* carrier newborns with a history of kidney stones had unremarkable 24-hour urine excretion[28], and heterozygous *SLC36A2* variants cause isolated hyperglycinuria[29].

| Phenotype before testing | Patients, n | Yield, % (95% CI) | Odds ratio (95% CI) or diagnoses, n | $q$ |
| --- | --- | --- | --- | --- |
| **Glomerulopathy (n = 255)** | | | | |
| Haematuria | | | 2.63 (1.32–5.24) | 0.0098 |
| Present | 66 | 50 (38–62) | *COL4A3–5* 33 (100%) | |
| Absent | 86 | 28 (20–38) | *COL4A3–5* 16 (67%) | |
| Not measured before testing | 103 | 31 (23–41) | | |
| Nephrotic-range proteinuria | | | 0.68 (0.27–1.70) | 0.48 |
| Present | 35 | 29 (16–45) | | |
| Absent | 188 | 35 (29–42) | | |
| Not measured before testing | 32 | 41 (26–58) | | |
| **Tubulopathy or nephrolithiasis (n = 272)** | | | | |
| Documented nephrolithiasis | | | 0.48 (0.24–0.98) | 0.057 |
| Present | 215 | 18 (14–24) | *SLC3A1* 14, *SLC34A3* 6, *SLC7A9* 6 | |
| Not documented | 56 | 30 (20–43) | *SLC12A3* 10, *KCNJ1* 2, *PHEX* 2 | |
| Hypokalaemia | | | 2.93 (1.13–7.63) | 0.055 |
| Present | 22 | 41 (23–61) | | |
| Absent | 239 | 18 (14–23) | | |
| Not measured before testing | 11 | 36 (15–65) | | |
| Hypomagnesaemia | | | 3.76 (1.28–11.02) | 0.055 |
| Present | 15 | 47 (25–70) | | |
| Absent | 242 | 19 (14–24) | | |
| Not measured before testing | 15 | 27 (11–52) | | |
| Documented nephrolithiasis, by age at testing (years) | | | | |
| 18–39 | 101 | 22 (15–31) | | |
| 40–59 | 91 | 14 (8.5–23) | | |
| ≥60 | 23 | 17 (7.0–37) | | |
| Meta-analysis estimate (Schott et al.) | | | | |
| Nephrolithiasis or nephrocalcinosis (8 studies) | — | 16 (7.1–33) | | |
| Tubulopathy (15 studies) | — | 49 (30–69) | | |
| Diagnosed stone formers with only single heterozygous findings in recessive genes | 13/39 | 33 of diagnosed | Findings by gene, n | |
| Monoallelic findings questioned in adult stone formers (Münch et al.) | | | *SLC7A9* 3, *SLC34A1* 1 | |
| Other genes annotated only as autosomal recessive | | | *SLC34A3* 3, *AGXT* 1, *ATP6V1B1* 1, *SI* 1 | |

| Phenotype before testing | Patients, n | Yield, % (95% CI) | Odds ratio (95% CI) or diagnoses, n | *q* |
| --- | --- | --- | --- | --- |
| Genes annotated as autosomal dominant and recessive | | | *SLC7A9* 1, *SLC4A1* 1, *SLC2A9* 1, *SLC36A2* 1 | |

**Supplementary Table S11.** Consequences of a genetic diagnosis documented in the clinical notes after the report, in the 398 diagnosed patients with a clinical record (median follow-up 31 months). Linked to the result: the notes stated the genetic result as the reason, or decided the action in the note that communicated the result and justified it there by the diagnosed disease. The second column adds actions specific to the diagnosed disease that were documented after the report without a stated reason. A patient can have several consequences. Patients whose notes did not mention the result count as without consequence, so all shares are minimum estimates.

| Consequence | Linked to the result in the notes, n (%) | Including those without a stated reason, n (%) |
| --- | ---: | ---: |
| **Any consequence** | 98 (25%) | 140 (35%) |
| **Any management change** | 62 (16%) | 100 (25%) |
| **Any consequence for relatives or family planning** | 60 (15%) | 68 (17%) |
| Treatment started | 24 (6.0%) | 45 (11%) |
| Treatment stopped or not started | 12 (3.0%) | 12 (3.0%) |
| Kidney biopsy not needed | 1 (0.3%) | 1 (0.3%) |
| New screening or referral | 27 (6.8%) | 48 (12%) |
| Related living donor assessed with the result | 3 (0.8%) | 3 (0.8%) |
| Testing or counselling of relatives recommended | 55 (14%) | 62 (16%) |
| Relatives tested genetically | 7 (1.8%) | 7 (1.8%) |
| Reproductive counselling | 6 (1.5%) | 7 (1.8%) |

**Supplementary Table S11b.** Consequences linked to the result by diagnosed gene, clinical indication at testing and comparison of the diagnosis with the disease suspected before testing. Indications with fewer than 3 diagnosed patients are not shown. The comparison with the suspected disease is limited to patients whose notes mentioned the result.

| Subgroup | Patients | Any management change, n (%) | Any consequence for relatives or family planning, n (%) |
| --- | --- | --- | --- |
| **Diagnosed gene** | | | |
| *PKD1* or *PKD2* | 189 | 14 (7.4%) | 10 (5.3%) |
| Other genes | 209 | 48 (23%) | 50 (24%) |
| **Clinical indication** | | | |
| Glomerulopathy | 92 | 18 (20%) | 19 (21%) |
| Tubulopathy / nephrolithiasis | 56 | 23 (41%) | 12 (21%) |
| Cystic kidney disease | 209 | 16 (7.7%) | 14 (6.7%) |
| CKDx panel | 11 | 2 (18%) | 2 (18%) |
| Complement-mediated kidney disease | 7 | 1 (14%) | 5 (71%) |
| CAKUT | 5 | 2 (40%) | 3 (60%) |
| Nephronophthisis-related ciliopathy | 3 | 0 (0%) | 0 (0%) |
| ADTKD | 8 | 0 (0%) | 3 (38%) |

| Subgroup | Patients | Any management change, n (%) | Any consequence for relatives or family planning, n (%) |
|---|---|---|---|
| **Diagnosis compared with the suspected disease** | | | |
| Matched the suspected disease | 196 | 47 (24%) | 41 (21%) |
| Different disease than suspected | 18 | 6 (33%) | 12 (67%) |
| No specific disease suspected | 22 | 9 (41%) | 7 (32%) |

**Supplementary Table S12.** Diagnostic yield of the 1,127 patients under stricter definitions of a genetic diagnosis. A diagnosed patient was retained if at least one primary finding met the definition. The 11 excluded findings in recessive genes concerned *AGXT*, *ALG6*, *ATP6V1B1*, *IFT172*, *PKHD1*, *SI* and *SLC34A3*.

| Definition of a genetic diagnosis | Diagnosed, n | Yield, % (95% CI) | Difference vs primary, n |
|---|---|---|---|
| Including possible diagnoses (VUS or risk allele only) | 444 | 39 (37–42) | +42 |
| Primary definition (pathogenic or likely pathogenic finding) | 402 | 36 (33–39) | 0 |
| Excluding a single heterozygous variant in a recessive gene | 396 | 35 (32–38) | −6 |
| Excluding a single heterozygous variant in *COL4A3* or *COL4A4* | 377 | 33 (31–36) | −25 |
| Both restrictions combined | 369 | 33 (30–36) | −33 |

**Supplementary Table S13.** Diagnostic yield of this cohort standardised to the indication mix of published cohorts[17,20–24]. Bold rows: crude yield of the comparator, our yield at its indication mix (direct standardisation, 95% CI) and observed to expected diagnoses at its yields per indication (O/E, indirect standardisation). Indented rows: comparator categories as published, the matched clinical indication groups here and their pooled yield. Merz et al. assigned categories after testing (mix only). Jayasinghe et al. counted VUS as negative, and Domingo-Gallego et al. included only onset before 30 years. The meta-analysis gives pooled yields without a mix. CKDx, chronic kidney disease of unexplained cause.

| Comparator and stratum | Matched indication in this cohort | Their n | Their yield, % | Our n | Our yield, % (95% CI) | O/E |
|---|---|---|---|---|---|---|
| This cohort, clinical indication at testing | | | | 1,104 | 36 (33–39) | |
| **Groopman et al. 2019**, US research cohorts, CKD | | 3,315 | 9.3 | | 26 (23–28) | 2.90 |
| Congenital or cystic renal disease | Cystic kidney disease; Nephronophthisis-related ciliopathy; CAKUT | 531 | 24 | 339 | 64 | |
| Glomerulopathy | Glomerulopathy; Complement-mediated kidney disease | 1,411 | 7.2 | 345 | 29 | |
| Diabetic nephropathy | No counterpart (yield 0) | 370 | 1.6 | — | 0 | |
| Hypertensive nephropathy | Monogenic hypertension | 319 | 2.5 | 13 | 0 | |

| Comparator and stratum | Matched indication in this cohort | Their n | Their yield, % | Our n | Our yield, % (95% CI) | O/E |
|---|---|---|---|---|---|---|
| Tubulointerstitial disease | Tubulopathy / nephrolithiasis; ADTKD | 244 | 4.5 | 303 | 21 | |
| Other | Other | 159 | 3.8 | 14 | 7.1 | |
| Nephropathy of unknown origin | CKDx | 281 | 17 | 90 | 12 | |
| **Dahl et al. 2023**, US community nephrology, panel | | 1,623 | 20.8 | | 24 (22–25) | 1.43 |
| Cystic nephropathy | Cystic kidney disease; Nephronophthisis-related ciliopathy | 262 | 50 | 300 | 71 | |
| Nephropathy associated with hypertension | Monogenic hypertension | 260 | 14 | 13 | 0 | |
| Proteinuric disease suggestive of primary glomerulopathy | Glomerulopathy | 236 | 17 | 277 | 34 | |
| Nephropathy associated with diabetes mellitus | No counterpart (yield 0) | 206 | 8.7 | — | 0 | |
| ESKD | CKDx | 190 | 15 | 90 | 12 | |
| CKD of unknown etiology | CKDx | 132 | 18 | 90 | 12 | |
| Nephrolithiasis with family history | Tubulopathy / nephrolithiasis | 58 | 8.6 | 289 | 19 | |
| Congenital nephropathy | CAKUT | 50 | 20 | 39 | 13 | |
| Early onset, severe, or familial hypertension | Monogenic hypertension | 46 | 11 | 13 | 0 | |
| Hematuria | Glomerulopathy | 45 | 33 | 277 | 34 | |
| Tubulointerstitial disease of unknown etiology | ADTKD | 44 | 14 | 14 | 57 | |
| Electrolyte and/or acid base disorder | Tubulopathy / nephrolithiasis | 43 | 26 | 289 | 19 | |
| Thrombotic microangiopathy | Complement-mediated kidney disease | 4 | 0 | 68 | 10 | |
| Not reported | Not weighted | 47 | | | | |
| **Merz et al. 2026**, German tertiary centre | | 256 | 38.7 | | 38 (34–41) | — |
| Cystic kidney diseases | Cystic kidney disease; Nephronophthisis-related ciliopathy | 82 | — | 300 | 71 | |
| Glomerulopathies | Glomerulopathy | 66 | — | 277 | 34 | |
| Tubulopathies | Tubulopathy / nephrolithiasis | 35 | — | 289 | 19 | |
| CAKUT | CAKUT | 52 | — | 39 | 13 | |
| CKD of unknown origin | CKDx | 21 | — | 90 | 12 | |
| **Jayasinghe et al. 2024**, Australian kidney genetics clinics | | 1,322 | 45.8 | | 42 (39–44) | 0.75 |
| Alport syndrome | Glomerulopathy | 206 | 62 | 277 | 34 | |
| Tubular disease | Tubulopathy / nephrolithiasis | 134 | 55 | 289 | 19 | |
| Cystic kidney disease | Cystic kidney disease; Nephronophthisis-related ciliopathy | 506 | 51 | 300 | 71 | |
| Glomerular disease | Glomerulopathy | 50 | 38 | 277 | 34 | |
| Other | CKDx; Other; Monogenic hypertension | 122 | 37 | 117 | 10 | |

| Comparator and stratum | Matched indication in this cohort | Their n | Their yield, % | Our n | Our yield, % (95% CI) | O/E |
|---|---|---|---|---|---|---|
| Complement-mediated | Complement-mediated kidney disease | 89 | 29 | 68 | 10 | |
| Nephrotic disease | Glomerulopathy | 142 | 29 | 277 | 34 | |
| CAKUT | CAKUT | 73 | 25 | 39 | 13 | |
| **Domingo-Gallego et al. 2022**, Spanish centres, onset before 30 years | | 460 | 65 | | 46 (43–49) | 0.58 |
| Cystic kidney diseases | Cystic kidney disease; Nephronophthisis-related ciliopathy | 208 | 77 | 300 | 71 | |
| Glomerulopathies | Glomerulopathy | 131 | 61 | 277 | 34 | |
| CAKUT | CAKUT | 82 | 38 | 39 | 13 | |
| Tubulopathies | Tubulopathy / nephrolithiasis | 33 | 76 | 289 | 19 | |
| ADTKD | ADTKD | 6 | 67 | 14 | 57 | |
| **Schott et al. 2025**, Meta-analysis, adults with CKD | | — | 40 | | — | 0.88 |
| Cystic kidney disease | Cystic kidney disease | — | 62 | 289 | 73 | |
| Ciliopathies | Nephronophthisis-related ciliopathy | — | 62 | 11 | 27 | |
| Tubulopathies | Tubulopathy / nephrolithiasis | — | 49 | 289 | 19 | |
| Tubulointerstitial kidney disease | ADTKD | — | 32 | 14 | 57 | |
| Glomerulopathies incl. collagenopathies | Glomerulopathy | — | 27 | 277 | 34 | |
| CAKUT | CAKUT | — | 21 | 39 | 13 | |
| aHUS | Complement-mediated kidney disease | — | 15 | 68 | 10 | |
| Other | Other | — | 14 | 14 | 7.1 | |
| Vascular incl. hypertensive | Monogenic hypertension | — | 13 | 13 | 0 | |
| CKD of unknown etiology | CKDx | — | 20 | 90 | 12 | |

**Supplementary Table S14.** Type IV collagen diagnoses by reported genotype (first table), phenotype at testing by genotype in patients with clinical data (second table) and the *COL4A5* founder allele (third table). Genotype percentages refer to the 96 patients with a type IV collagen diagnosis. All patients with a hemizygous *COL4A5* variant were men and all with a heterozygous variant women. eGFR, CKD-EPI 2021 in adults without kidney replacement therapy (KRT), shown when at least 3 values were available. Genotype groups with fewer than 3 patients with clinical data are not shown. Haematuria from the notes or urinalysis; hearing loss and family history from the notes. Age-adjusted contrasts: eGFR difference in mL/min/1.73 $m^2$ of men with a hemizygous vs women with a heterozygous *COL4A5* variant ($P = 0.071$, $n = 40$); odds ratio of KRT with two or more vs one *COL4A3* or *COL4A4* variant ($P = 0.097$; crude Fisher odds ratio 6.75, $P = 0.04$). Third table: diagnosed patients with clinical data carrying the founder allele *COL4A5* p.(Gly624Asp) (20/54 (37%) of patients with a *COL4A5* diagnosis) against those with other *COL4A5* variants, by sex.

| Finding | n (%) |
| --- | --- |
| Patients with a type IV collagen diagnosis, n (% of diagnosed patients) | 96 (24%) |
| *COL4A5*, hemizygous | 26 (27%) |
| *COL4A5*, heterozygous | 28 (29%) |
| *COL4A3* or *COL4A4*, one heterozygous variant | 33 (34%) |
| *COL4A3* or *COL4A4*, two or more variants in the same gene | 8 (8.3%) |
| Variants in more than one type IV collagen gene | 1 (1.0%) |

| Phenotype at testing | *COL4A5* hemizygous | *COL4A5* heterozygous | *COL4A3* or *COL4A4*, one variant | *COL4A3* or *COL4A4*, ≥2 in one gene |
| --- | --- | --- | --- | --- |
| Patients with clinical data, n | 26 | 28 | 31 | 8 |
| Age, years, median [IQR] | 42 [33–51] | 36 [28–52] | 39 [35–52] | 60 [38–65] |
| Kidney replacement therapy, n/N | 9/26 | 2/28 | 4/31 | 4/8 |
| eGFR without KRT, median [IQR] (n) | 51 [26–97] (15) | 97 [46–122] (25) | 96 [46–113] (24) | 60 [41–79] (4) |
| Albuminuria category A3, n/N measured | 13/23 | 8/26 | 9/25 | 7/8 |
| Haematuria, n/N | 16/26 | 24/28 | 21/31 | 5/8 |
| Hearing loss, n/N | 8/26 | 3/28 | 1/31 | 3/8 |
| Family history of kidney disease, n/N | 13/26 | 20/28 | 14/31 | 1/8 |
| Age-adjusted contrast (95% CI) | −22.4 (−46.8 to 2.0) | | | 4.9 (0.75–32) |

| Phenotype at testing | Men, p.(Gly624Asp) | Men, other *COL4A5* | Women, p.(Gly624Asp) | Women, other *COL4A5* |
| --- | --- | --- | --- | --- |
| Patients with clinical data, n | 7 | 19 | 13 | 15 |
| Age at testing, median, years | 46 | 39 | 42 | 33 |
| Kidney replacement therapy, n/N | 0/7 | 9/19 | 1/13 | 1/15 |
| eGFR without KRT, median (n) | 51 (7) | 63 (8) | 94 (12) | 109 (13) |

**Supplementary Table S15.** Availability of clinical data before testing in the 1,116 patients with a clinical record. Patients without notes or values before testing count as not documented. Childhood onset: documented absent means a documented onset in adulthood. Extrarenal manifestations were recorded by organ system, so their absence was not documented separately. Laboratory values: patients with a value before testing among those eligible. Not documented does not mean absent.

| Variable | Present or available, n (%) | Documented absent, n (%) | Not documented or not measured, n (%) |
| --- | --- | --- | --- |
| **Patients with a clinical record** | | | |
| Clinical record | 1,116 (99%) | — | — |
| Coded diagnoses or laboratory values before testing | 1,109 (99%) | — | — |
| Clinical notes before testing | 1,096 (98%) | — | — |
| **Clinical characteristics (clinical notes; kidney replacement therapy also coded diagnoses; haematuria also laboratory)** | | | |
| Family history of kidney disease | 425 (38%) | 268 (24%) | 423 (38%) |

| Variable | Present or available, n (%) | Documented absent, n (%) | Not documented or not measured, n (%) |
| --- | --- | --- | --- |
| Childhood onset | 161 (14%) | 557 (50%) | 398 (36%) |
| Extrarenal manifestations | 343 (31%) | — | 773 (69%) |
| Kidney cysts | 372 (33%) | 20 (1.8%) | 724 (65%) |
| Kidney replacement therapy | 189 (17%) | 920 (82%) | 7 (0.6%) |
| Haematuria | 385 (34%) | 638 (57%) | 93 (8.3%) |
| **Laboratory values before testing** | | | |
| Serum creatinine (KDIGO G category), adults without kidney replacement therapy | 870 (95%) of 917 | — | 47 (5.1%) |
| Urine albumin or protein (KDIGO A category) | 992 (89%) of 1,116 | — | 124 (11%) |
| Urine erythrocyte count or dipstick | 1,003 (90%) of 1,116 | — | 113 (10%) |

### Supplementary Figures

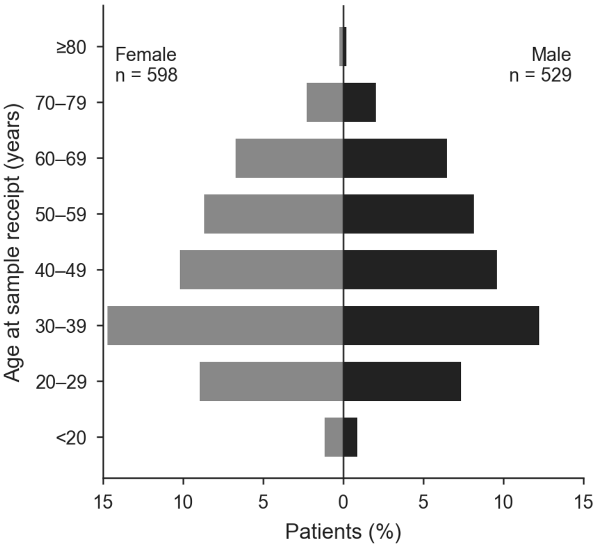


**Supplementary Figure S1.** Age and sex distribution of the 1,127 patients at testing.

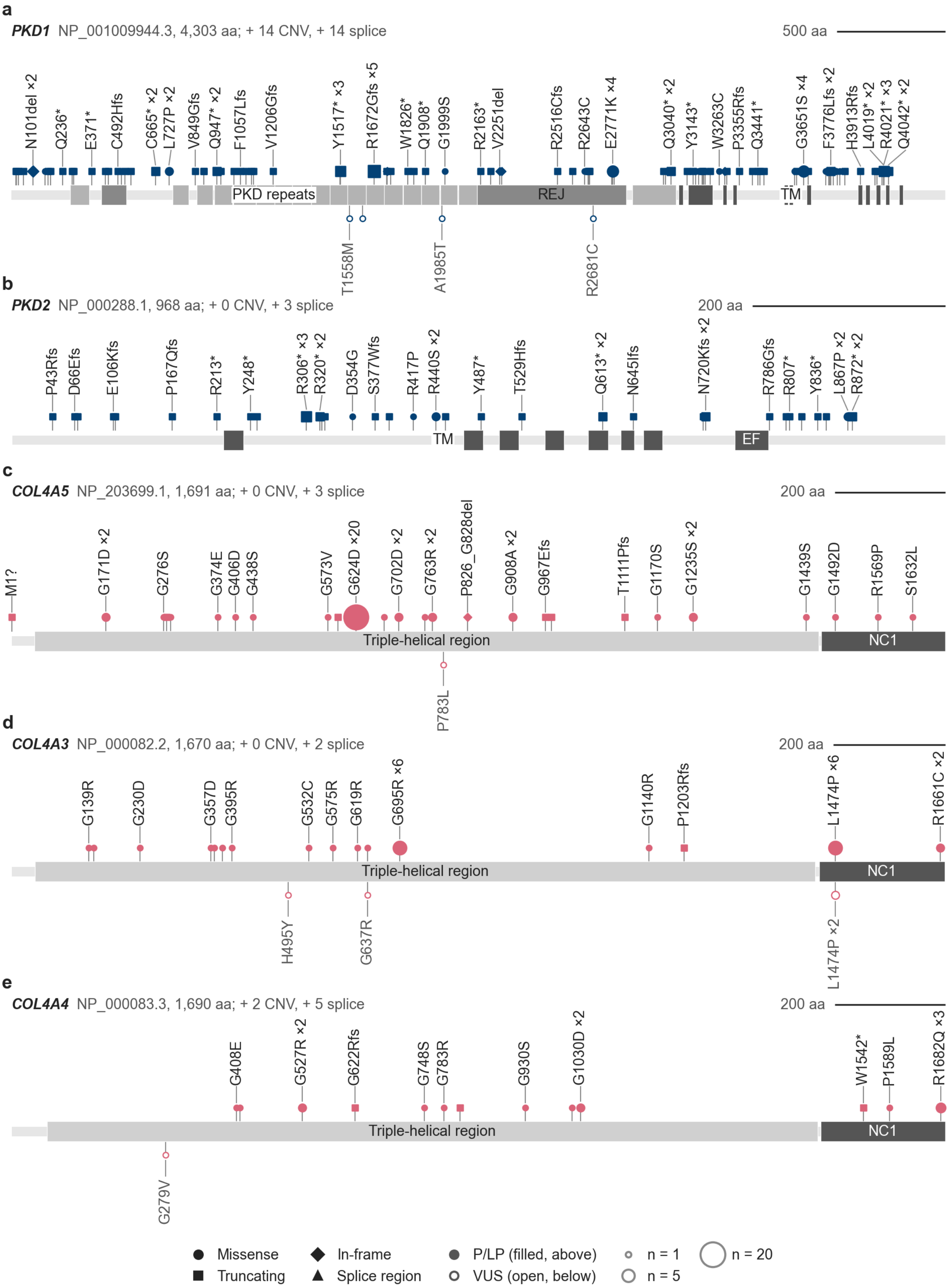



**Supplementary Figure S2.** Primary findings of diagnosed patients on the proteins encoded by *PKD1* (a), *PKD2* (b), *COL4A5* (c), *COL4A3* (d) and *COL4A4* (e). Pathogenic and likely pathogenic variants are shown above the protein (filled), VUS below (open), each with the class it was reported with. Marker area, number of patients; shape, predicted consequence;

colour, disease group. Protein changes in two or more patients are always labelled (one-letter amino acid code, ×n patients), others where space allows. CNVs and variants without a predicted protein change (splice region) are counted beside each gene. Domains from UniProt: TM, transmembrane helix; REJ, receptor for egg jelly; GAIN-B, GPCR autoproteolysis-inducing domain; PLAT, polycystin-1, lipoxygenase, alpha-toxin domain; EF, EF-hand; NC1, non-collagenous domain 1.

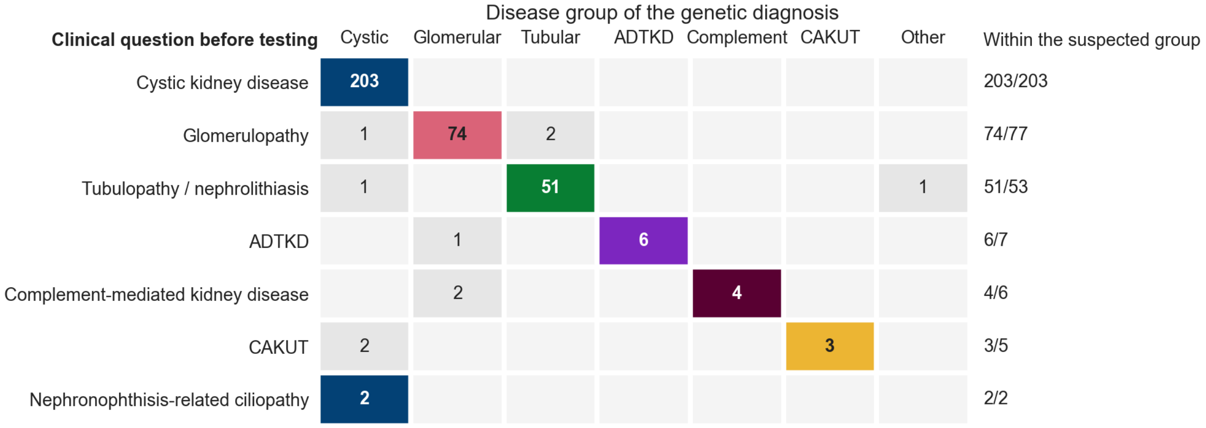

| | Disease group of the genetic diagnosis | | | | | | | |
| --- | --- | --- | --- | --- | --- | --- | --- | --- |
| **Clinical question before testing** | Cystic | Glomerular | Tubular | ADTKD | Complement | CAKUT | Other | Within the suspected group |
| Cystic kidney disease | **203** | | | | | | | 203/203 |
| Glomerulopathy | 1 | **74** | 2 | | | | | 74/77 |
| Tubulopathy / nephrolithiasis | 1 | | **51** | | | | 1 | 51/53 |
| ADTKD | | 1 | | **6** | | | | 6/7 |
| Complement-mediated kidney disease | | 2 | | | **4** | | | 4/6 |
| CAKUT | 2 | | | | | **3** | | 3/5 |
| Nephronophthisis-related ciliopathy | **2** | | | | | | | 2/2 |

**Supplementary Figure S3.** Clinical question before testing and disease group of the genetic diagnosis in the 353 diagnosed patients with a disease-specific clinical question in the notes. Each patient is counted once: in a suspected group if any diagnosis fell within it, otherwise in the group of the diagnosis. Numbers, patients. Coloured tiles, diagnosis in a disease group matching the clinical question (343/353 (97%) patients); grey tiles, diagnosis in another group; pale tiles, no patient; right column, patients diagnosed within the suspected group. Cystic, cystic kidney disease or ciliopathy; Glomerular, glomerulopathy; Tubular, tubulopathy or nephrolithiasis; Complement, complement-mediated kidney disease; Other, other or non-kidney disease; ADTKD, autosomal dominant tubulointerstitial kidney disease; CAKUT, congenital anomalies of the kidney and urinary tract.

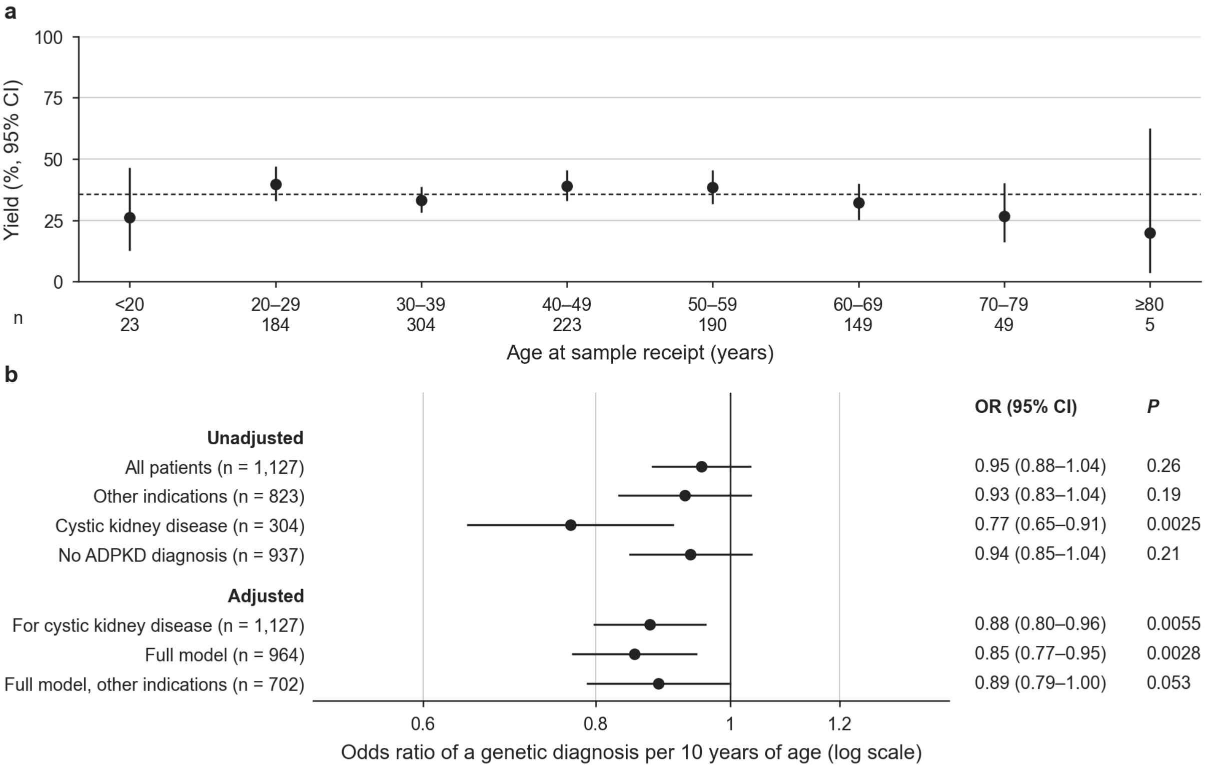



**Supplementary Figure S4.** Age and diagnostic yield. (a) Yield by age group in all 1,127 patients with 95% confidence intervals; dashed line, overall yield. (b) Odds ratio of a genetic diagnosis per 10 years of age with 95% confidence intervals: unadjusted in all patients, in orders with and without the cystic kidney disease indication and in patients without a *PKD1* or *PKD2* diagnosis (no ADPKD diagnosis). Adjusted estimates: for a cystic kidney disease order, and in the full model with indication, sex and capture kit among single-indication orders, with and without cystic kidney disease. The share of orders that included cystic kidney disease rose from 20% in patients younger than 30 years to 34% at 50 to 59 years. ADPKD, autosomal dominant polycystic kidney disease.

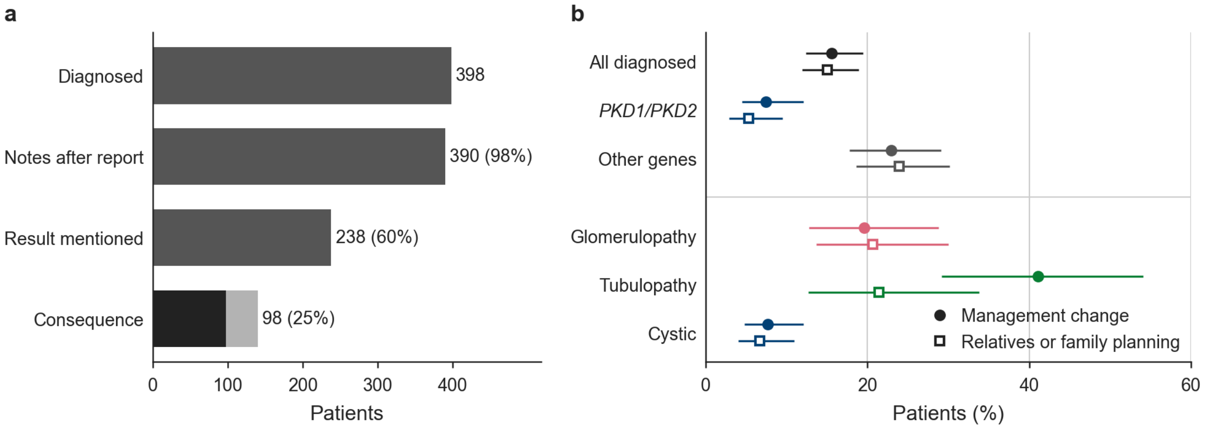



**Supplementary Figure S5.** Consequences of a genetic diagnosis in the 398 diagnosed patients with a clinical record. (a) Documentation after the report: patients with clinical notes after the report, notes mentioning the genetic result, and at least one consequence linked to the result (dark); light grey adds actions documented after the report without a stated reason. (b) Patients with a management change (filled circles) or a consequence for relatives or family planning (open squares) linked to the result, with 95% confidence intervals, by diagnosed gene and by clinical indication at testing; colours, disease groups. Patient numbers per row are given in Supplementary Table S11b.
